# Ultra-long-term subcutaneous electroencephalography reveals abnormal sleep architecture and sleep homeostasis in focal epilepsy

**DOI:** 10.64898/2026.12.23.26371302

**Authors:** Yichen Zhu, Tamir Avigdor, Jonas Duun-Henriksen, Guido Rubboli, Maria Vlachou, Sándor Beniczky, Birgit Frauscher

## Abstract

**Objective:** To use ultra-long-term home subcutaneous electroencephalography (sqEEG) to assess whether sleep architecture and sleep homeostasis differ between nights without seizures in patients with focal epilepsy and nights in healthy controls, and whether seizures are associated with further changes.

**Methods:** We recorded 12 adults with focal epilepsy for 29–175 days and 20 healthy controls for 279–365 days. Sleep architecture analyses included 706 interictal patient-nights and 6,883 control-nights. Interictal nights had no detected seizures within 36 h before or after sleep onset. The primary outcome was the between-group difference in overnight slow-wave slope downscaling, quantified as the symmetric percentage difference between sleep halves. Age-adjusted mixed-effects models compared groups. Within-patient models examined seizure timing and interactions with a history of focal to bilateral tonic–clonic seizures (FBTCS). We report Benjamini–Hochberg-adjusted p values as q.

**Results:** Downscaling was attenuated on interictal nights (−19.9% vs −33.1% in controls, difference 13.2 percentage points, q < .001). Patients had more wake after sleep onset (51 vs 29 min, q = .048) and smaller overnight changes in the proportions of N3 and REM sleep (q = .009 and .048, respectively). Total sleep time and whole-night N2, N3 and REM durations did not differ significantly. On 31 nights with seizures during the main sleep period, downscaling was further attenuated (estimated difference +7.7 percentage points, q = .002), without significant changes in sleep architecture. On nights with seizures before or during the sleep period, mean slow-wave slope changed by +15.5% in patients having a history of FBTCS vs. −0.2% in those without (interaction q < .001).

**Significance:** Ultra-long-term home recordings revealed sleep fragmentation, altered overnight sleep organization and attenuated interictal downscaling in focal epilepsy. Seizures during the sleep period were associated with further attenuation of downscaling.

## Introduction

Sleep supports learning and memory. Sleep complaints and cognitive difficulties are common in people with epilepsy.^1,2^ One potential link is the overnight decline in the slope of non–rapid eye movement (NREM) slow waves, a marker of sleep homeostasis.^3–5^ In focal epilepsy, a smaller decline has been associated with poorer cognitive performance.^6^

Whether these changes characterize habitual sleep in focal epilepsy remains uncertain. Most studies cover one or two laboratory nights or a short hospitalization for epilepsy monitoring, sometimes with antiseizure medication tapering. In a systematic review restricted to studies with an adaptation night or ambulatory recording, only one of five studies reported differences in sleep architecture.^7^ Moreover, many seizures during sleep go unreported,^8,9^ making it difficult to identify interictal nights without prolonged EEG monitoring. Studies have reported poorer sleep continuity and reduced rapid eye movement (REM) sleep,^10,11^ but findings for total sleep time and sleep stages have varied.^10,12–14^

Recording EEG at home over many nights offers a way to distinguish habitual sleep patterns from changes around seizures. Sustained use of external EEG systems can be challenging.^15^ Chronic intracranial recordings have provided important insights into sleep and seizures at home,^16,17^ but implantation limits the populations in whom such comparisons are feasible. Subcutaneous EEG (sqEEG) yields signals similar to those from nearby scalp electrodes,^18^ permits months of home monitoring,^19^ and supports objective seizure detection^20,21^ and automated sleep staging.^22^ Year-long recordings in healthy participants have demonstrated fluctuations in sleep homeostasis over weeks and months^23^ and provide a comparison cohort recorded with the same device.^24^

We used ultra-long-term home sqEEG to compare sleep architecture and its overnight dynamics between adults with focal epilepsy on interictal nights and healthy controls. Our primary question was whether patients showed an attenuated overnight decline in slow-wave slope, which reflects cortical synchronization and typically declines as sleep pressure dissipates.^4,25^ We then examined whether sleep measures differed in relation to seizures before, during or after the main sleep period. Finally, we explored whether seizure-associated changes differed by history of focal to bilateral tonic–clonic seizures (FBTCS), given their association with sudden unexpected death in epilepsy^26^ and the reported link between this risk and overnight slow-wave activity dynamics.^27^

## Methods

Further details are given in the Supplementary Methods.

### Participants and recordings

We analyzed home recordings from 12 adults with focal epilepsy (February 2017 to September 2023) and 20 healthy controls (September 2020 to July 2022).^28^ Patients were aged 48 ± 12 years (mean ± SD, eight women) and controls 32 ± 13 years (11 women). Recording spans ranged from 29 to 175 days in patients and 279 to 365 days in controls. Six patients had a documented history of FBTCS (Table 1).

**Table 1.** Characteristics and recording spans of patients with focal epilepsy.

| **Patient** | **Age range<br>(y)** | **Sex** | **Diagnosis** | **Seizure history** | **Recording span (days)** | **Annotated seizures** |
|---|---|---|---|---|---|---|
| 1 | 40-49 | F | MTLE | FPCS | 29 | 0 |
| 2 | 20-29 | F | MTLE | FPCS | 80 | 25 |
| 3 | 60-69 | M | MTLE | FICS, FBTCS | 48 | 9 |
| 4 | 40-49 | F | MTLE | FICS, FBTCS | 75 | 17 |
| 5 | 40-49 | F | MTLE | FPCS | 83 | 5 |
| 6 | 30-39 | F | MTLE | Uncertain | 69 | 12 |
| 7 | 40-49 | M | MTLE | FICS, FBTCS | 70 | 1 |
| 8 | 30-39 | F | MTLE | FICS, FBTCS | 88 | 24 |
| 9 | 50-59 | M | FLE | FICS, FBTCS | 150 | 17 |
| 10 | 50-59 | F | TLE (MRI negative) | FICS, FBTCS | 130 | 32 |
| 11 | 70-79 | M | MTLE (bilateral) | FPCS | 162 | 37 |
| 12 | 50-59 | F | FLE | FICS, FPCS | 175 | 0 |

MTLE, mesial temporal lobe epilepsy. FLE, frontal lobe epilepsy. TLE, temporal lobe epilepsy. FPCS, focal preserved consciousness seizure. FICS, focal impaired consciousness seizure. FBTCS, focal to bilateral tonic–clonic seizure.
Patient 6 was grouped with patients without a documented FBTCS history. Figure S15 shows the sensitivity analysis excluding this patient.

This study was approved by the Scientific Ethics Committee of Region Zealand, Denmark (reference numbers: SJ-778 and SJ-861). Informed consent was obtained from all participants, and the study adhered to the Declaration of Helsinki.

All participants used the 24/7 EEG SubQ device (UNEEG Medical A/S, Lillerød, Denmark). The three-contact lead provided two derivations sampled at 207 Hz (Figure 1A). Lead position and orientation were individualized according to the presumed seizure onset zone in patients^18^ and were centrotemporal in controls.^28^ Patients were asked to record continuously except during charging. Controls recorded from bedtime to awakening. Recordings averaged approximately 20 and 8.4 h/day.

**Figure 1.**
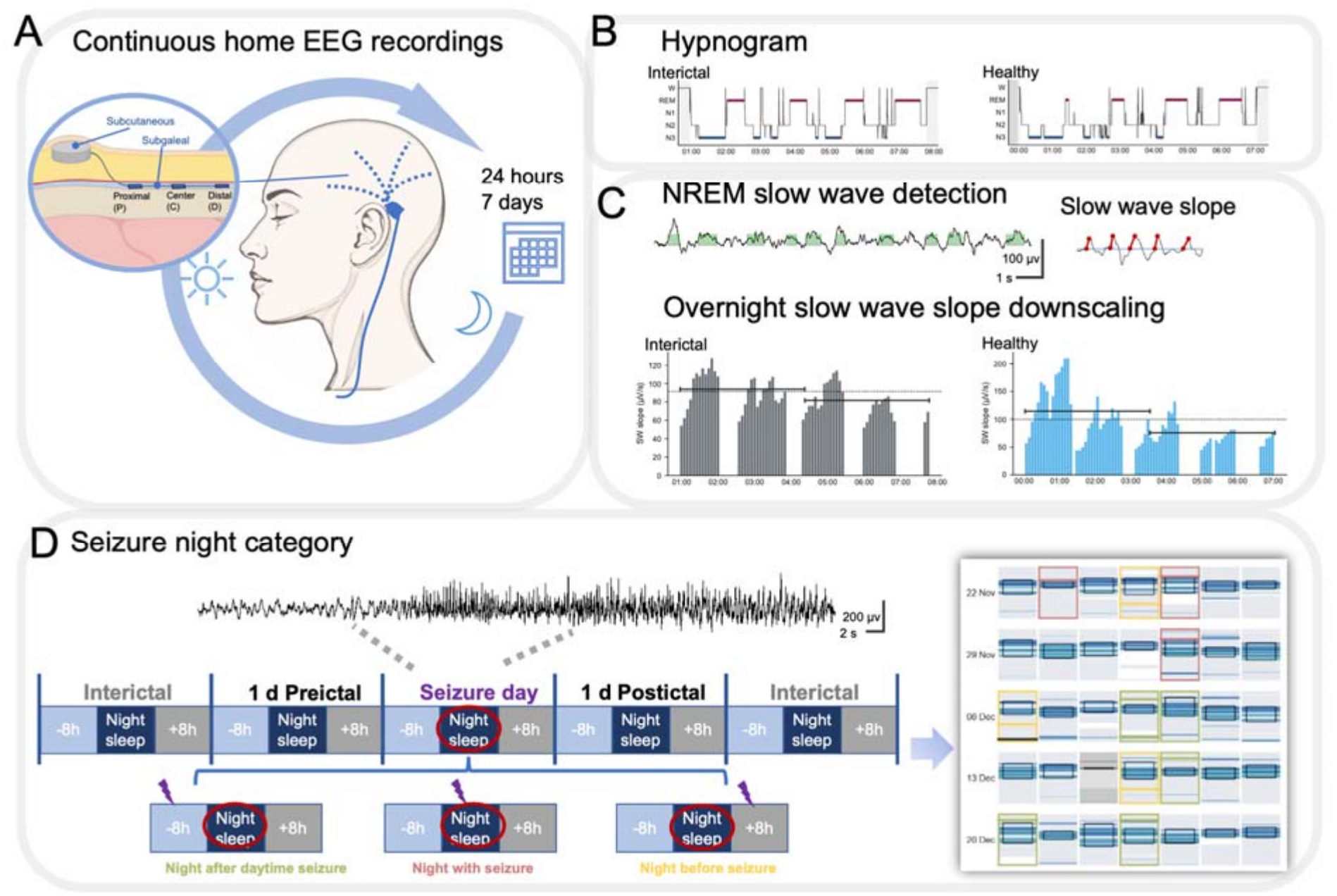
Recording device, sleep measures and seizure timing. (A) Example of temporal lead placement. Dashed lines indicate possible orientations. Patients were instructed to record continuously and controls to record overnight. Three contacts (distal, D, central, C, and proximal, P) provide channels D–C and P–C. Their difference gives the D–P derivation. (B) Example hypnograms on an interictal night and a control night. Sleep was staged in 30-s epochs with adapted U-Sleep.^22,29^ (C) Slow waves (green) in artifact-free N2 and N3 sleep. Slope is the absolute negative-peak amplitude divided by the time from the preceding zero crossing to the peak. The lower plots show 5-min mean slopes. Horizontal lines mark the means for the two halves of the main sleep period. (D) The three timing categories are shown below the timeline. Green indicates a seizure in the 8 h before sleep onset, pink a seizure during the main sleep period, and yellow a seizure in the 8 h after awakening with none before or during the sleep period. Nights with seizures both before and during the sleep period were excluded from these timing categories. The day labels are schematic. The interictal reference required no detected seizure from 36 h before to 36 h after sleep onset. The calendar shows one week per row and 17:00 to 17:00 per cell. Blue denotes NREM sleep and green REM sleep. Gray cells indicate exclusions after quality control.

Sleep was staged in 30-s epochs using a version of U-Sleep adapted and validated for sqEEG.^22,29^ Board-certified epileptologists verified seizures detected by the EpiSight algorithm.^20^ A hypnogram-based algorithm identified the main sleep period and allowed intervening wake periods of up to 2 h. We screened for incomplete recordings using each participant’s habitual sleep interval. Of 8,357 scored nights, 485 (5.8%) were excluded, including 50 with daylight-saving time transitions. We retained sleep periods shorter than 3 h for architecture analyses but excluded them from downscaling analyses. Appendix S1 describes sleep-period selection, quality control and signal processing.

### Night classification

Interictal nights had no detected seizure from 36 h before to 36 h after sleep onset. We distinguished nights with seizures in the 8 h before sleep onset, during the main sleep period, or in the 8 h after final awakening (Figure 1D). The last category required no seizure in the preceding two intervals. Nights with seizures both before and during the sleep period were excluded from the three timing categories but included in pooled analyses of seizures before or during the sleep period. We also examined adjacent preictal and postictal nights (Figure S1).

### Sleep architecture and slow waves

We measured total sleep time, wake after sleep onset (WASO) and time in N2, N3, N2 + N3 and REM sleep. We divided the main sleep period at its clock-time midpoint and calculated the proportions of sleep in each half spent in N3 and REM. Redistribution was the second-half proportion minus the first-half proportion, in percentage points (pp). Each half required at least 30 min of sleep.

We derived a bipolar signal between the distal and proximal contacts and detected negative half-waves lasting 0.25–1.0 s in artifact-free N2 and N3 sleep after filtering at 0.5–4 Hz (Figure 1C).^4^ We excluded waves in the hour after each seizure to limit the influence of immediate postictal slowing. For each wave, slope was the absolute negative-peak amplitude divided by the time from the preceding zero crossing to the peak. We averaged slopes across waves within each interval.

The downscaling index was the symmetric percentage difference between mean slopes in the two halves of the main sleep period, calculated as 200 × (S₂ − S₁)/(S□ + S□), where S₁ and S₂ denote first- and second-half means. More negative values indicate a greater decline. We also examined stage-specific indices, the N3-to-N2 slope ratio and slope trajectories over cumulative N2 + N3 sleep.

### Statistical analysis

The primary outcome was the difference in the downscaling index between patients’ interictal nights and control nights. All other analyses were exploratory. We fitted night-level linear mixed-effects models by restricted maximum likelihood (statsmodels 0.14.5, Python 3.13). Between-group models included group, age per decade centered at 38 years and a participant-specific random intercept. We assessed variability across nights using one SD or coefficient of variation per participant and linear regression adjusted for age.

Within-patient analyses included only patients with both interictal nights and nights in the relevant seizure category. We expressed each night relative to that patient’s interictal mean, using ratios for total sleep time, stage durations and slope, and differences for WASO, redistribution and downscaling. Models included night category as a fixed effect and patient-specific random intercepts and slopes for night category. We tested the interaction between night category and history of FBTCS. We used the Mann–Whitney U test to compare the distributions of individual mean slope changes across the two history groups. Slope measures, slope ratios and within-patient duration ratios were analyzed on the log scale. Appendix S1 details model fitting and sensitivity analyses.

We used Wald tests and 95% confidence intervals (CIs) for mixed-model estimates. We controlled the false discovery rate within each family of tests using the Benjamini–Hochberg procedure and report adjusted p values as q (significance threshold .05). Figure legends identify the families. Because Wald inference can be liberal with few participants, we repeated key analyses using one value per participant. Additional analyses included eight age-matched pairs, shorter control recordings, different postictal exclusions and a division into halves containing equal amounts of N2 + N3 sleep. We report nominal p values for participant-level and subset analyses unless otherwise specified.

## Results

### Interictal sleep architecture

Sleep architecture analyses included 706 interictal patient-nights and 6,883 control-nights. Patients had more WASO than controls (51 vs 29 min, difference 22 min, 95% CI 5–39, q = .048). Total sleep time (418 vs 427 min), N2, N3, combined N2 + N3 and REM durations did not differ significantly (all q ≥ .86, Figure 2A).

**Figure 2.**
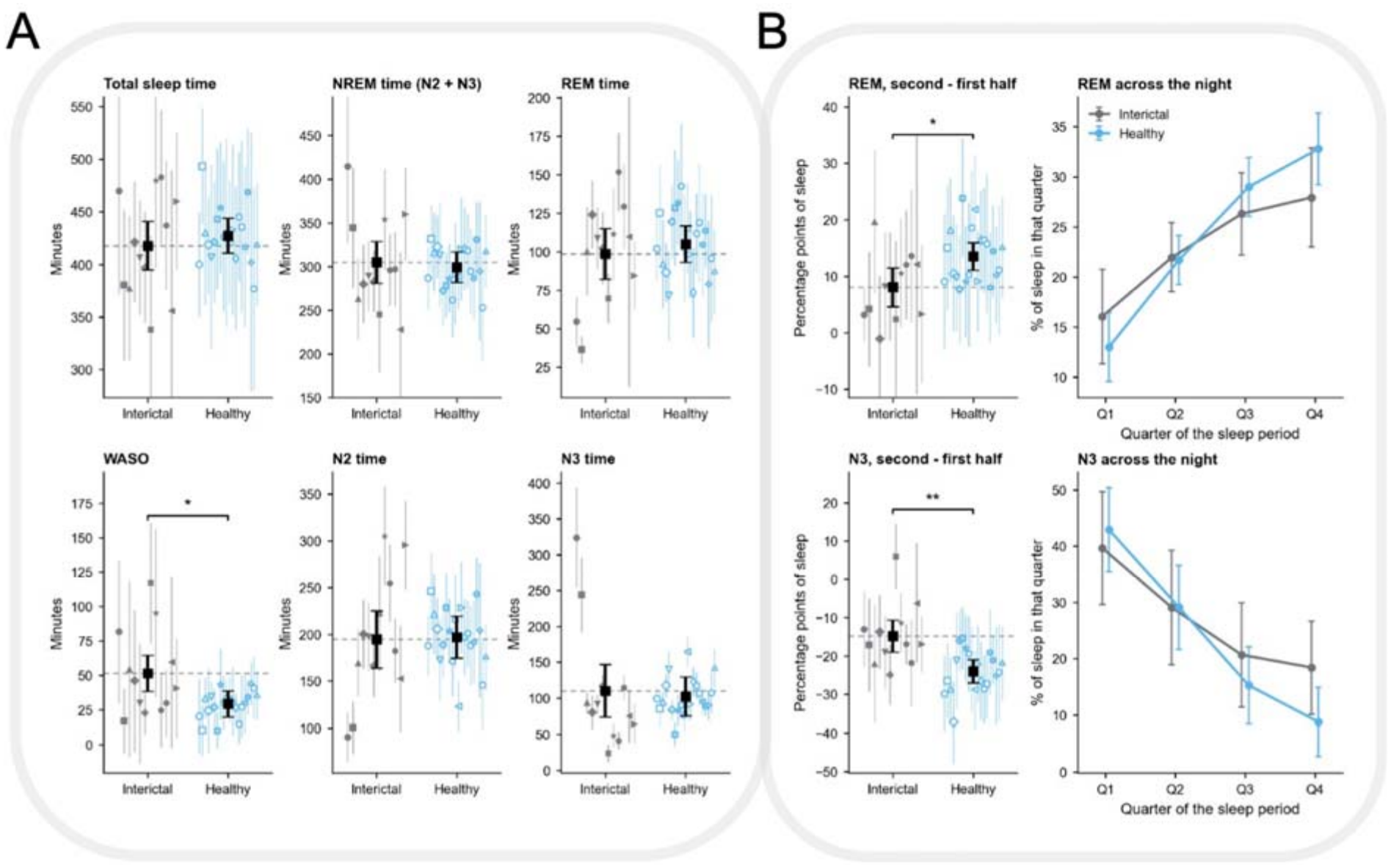
Interictal sleep architecture and overnight redistribution of N3 and REM. Patients’ interictal nights (gray, 706 nights, 12 patients) were compared with healthy controls (blue, 6,883 nights, 20 participants, Figure 1D). (A) Total sleep time, NREM time (N2 + N3), REM duration, WASO, N2 duration and N3 duration. (B) Left panels, difference in the proportion of sleep spent in REM or N3 between the second and first halves of the sleep period, expressed in percentage points (second half minus first half). Halves were defined by the clock-time midpoint of the sleep period. Right panels, proportion of sleep spent in REM or N3 within each quarter (Q1–Q4) of the sleep period. Points show group estimates with 95% confidence intervals. In A and left panels of B, symbols show participant means and bars show between-night SDs (hollow, controls, filled, patients). Black squares show group estimates with 95% CIs. Dashed horizontal lines indicate patient-group estimates. Comparisons used night-level linear mixed-effects models with a participant-specific random intercept and adjustment for age. Estimates are shown at age 38 years. P values were adjusted using the Benjamini–Hochberg procedure separately across the 8 measures in A and the left panels of B and the eight quarter-specific comparisons in B. One and two asterisks indicate q < .05 and q < .01, respectively.

The proportion of sleep spent in N3 between the first half and second half of the night declined by 14.8 pp in patients and 24.0 pp in controls (difference +9.2 pp, q = .009). The REM proportion increased by 8.1 and 13.6 pp (difference −5.5 pp, q = .048). The quarter-by-quarter profiles showed the same pattern, with no single quarter differing significantly after correction (all q ≥ .58, Figure 2B). In the eight age-matched pairs, the differences were +31 min for WASO (p = .053), +10.1 pp for N3 redistribution (p = .019) and −5.6 pp for REM redistribution (p = .041, Figure S2). The difference in N3 redistribution also persisted in the participant-level analysis (Figure S3).

### Interictal downscaling

Slow-wave analyses included 688 interictal nights from 12 patients and 6,825 nights from 20 controls. The mean downscaling index was −19.9% in patients and −33.1% in controls, corresponding to a 13.2 pp smaller decline in patients (q < .001, Figure 3B). The difference was similar in eight age-matched pairs (+13.7 pp, p = .003, Figure S4B) and persisted when participant means were the unit of analysis (p < .001, Figure S5B). Whole-night mean slope did not differ significantly (q = .34, Figure 3A).

**Figure 3.**
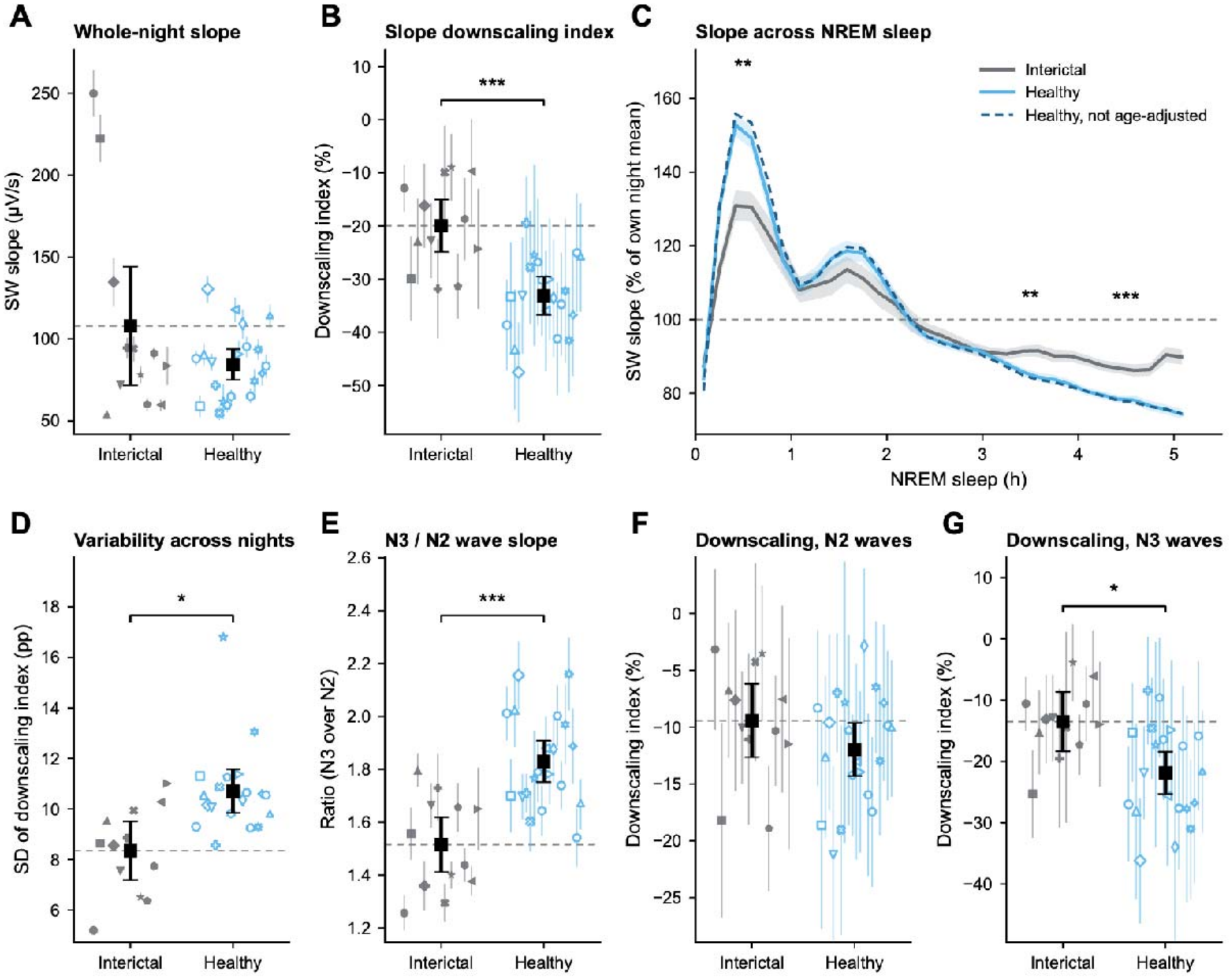
Interictal slow-wave slope and overnight downscaling. Analyses included 688 interictal nights (gray, 12 patients) and 6,825 control nights (blue, 20 participants). (A) Whole-night mean slow-wave (SW) slope (µV/s). (B) Slope downscaling index. (C) SW slope across cumulative NREM (N2 + N3) sleep in 10-min bins, expressed as a percentage of each participant’s whole-night mean. Solid lines and bands show age-adjusted group estimates (±1 SE) at the mean participant age of 38 years. The dashed line shows the controls’ mean curve without age adjustment. Asterisks indicate significant hourly group differences in the age-adjusted model. (D) Within-participant variability in the downscaling index, measured as the SD across nights and shown at the mean participant age of 38 years. Symbols represent individual participants. Black squares show age-adjusted group estimates with 95% CIs. (E) Ratio of whole-night mean N3-wave to N2-wave slope, measured from the same electrode on the same night. (F, G) Downscaling indices for N2 (F) and N3 (G), including only nights with at least 300 waves of the corresponding stage in each half. In A, B, and E–G, symbols show participant means and bars show between-night SDs (hollow, controls, filled, patients). Black squares show group estimates with 95% CIs. Dashed lines indicate patient-group estimates. Comparisons used night-level linear mixed-effects models with a participant-specific random intercept and adjustment for age. Estimates are shown at age 38 years. Hourly comparisons in C used the same approach. Panel D used linear regression of the participants’ SDs on group and age. Measures in A, C, and E were tested on a log scale. P values were adjusted using the Benjamini–Hochberg procedure separately across two measures in A–B, five hourly comparisons in C, the ten variability measures (D and Figure S7), and three measures in E–G. One, two and three asterisks indicate q < .05, q < .01 and q < .001, respectively.

Relative to each participant’s whole-night mean, slope was 8.0% lower in patients than in controls in the first NREM hour (q = .005), similar in hours 2 and 3, and 11.5% higher in hour 5 (q < .001, Figure 3C). Because each trajectory was normalized to its own mean, the lower start and higher end describe a single flatter decline.

The within-participant SD of the index was 2.4 pp lower in patients after age adjustment (q = .042, Figure 3D). The difference was similar in the age-matched sample (−2.8 pp, p = .01). When controls contributed as many nights as randomly selected patients, the estimated differences were −1.8 pp for consecutive nights and −2.2 pp for randomly sampled nights (median nominal p values across 1,000 draws of .043 and .020, respectively, Figure S6). Variability did not differ significantly for the other nine measures (all q ≥.36, Figure S7).

The ratio of mean N3 to N2 slope was lower in patients (1.51 vs 1.83, −17%, q < .001). The between-group difference in the downscaling index was +8.4 pp in N3 (q = .015) and +2.5 pp in N2 (q = .24, Figure 3E–G).

### Seizure timing and overnight changes

On 31 nights with seizures during the main sleep period, the downscaling index was 7.7 pp higher than on the same patients’ interictal nights (q = .002, Figure 4A). All five patients showed this direction of change, and the participant-level comparison yielded nominal p < .05 (Figure S8A). Whole-night mean slope did not differ significantly (+9.8%, q = .12). Differences in slope were +2.3% in the first NREM hour (q = .85), +8.7% in hour 3 (q = .002) and +11.7% in hour 4 (q < .001, Figure 4B,C). The N3-to-N2 slope ratio was lower and downscaling within N2 was attenuated (both q < .05, Figure S9A,B). The N3-specific difference was not significant (Figure S9C).

**Figure 4.**
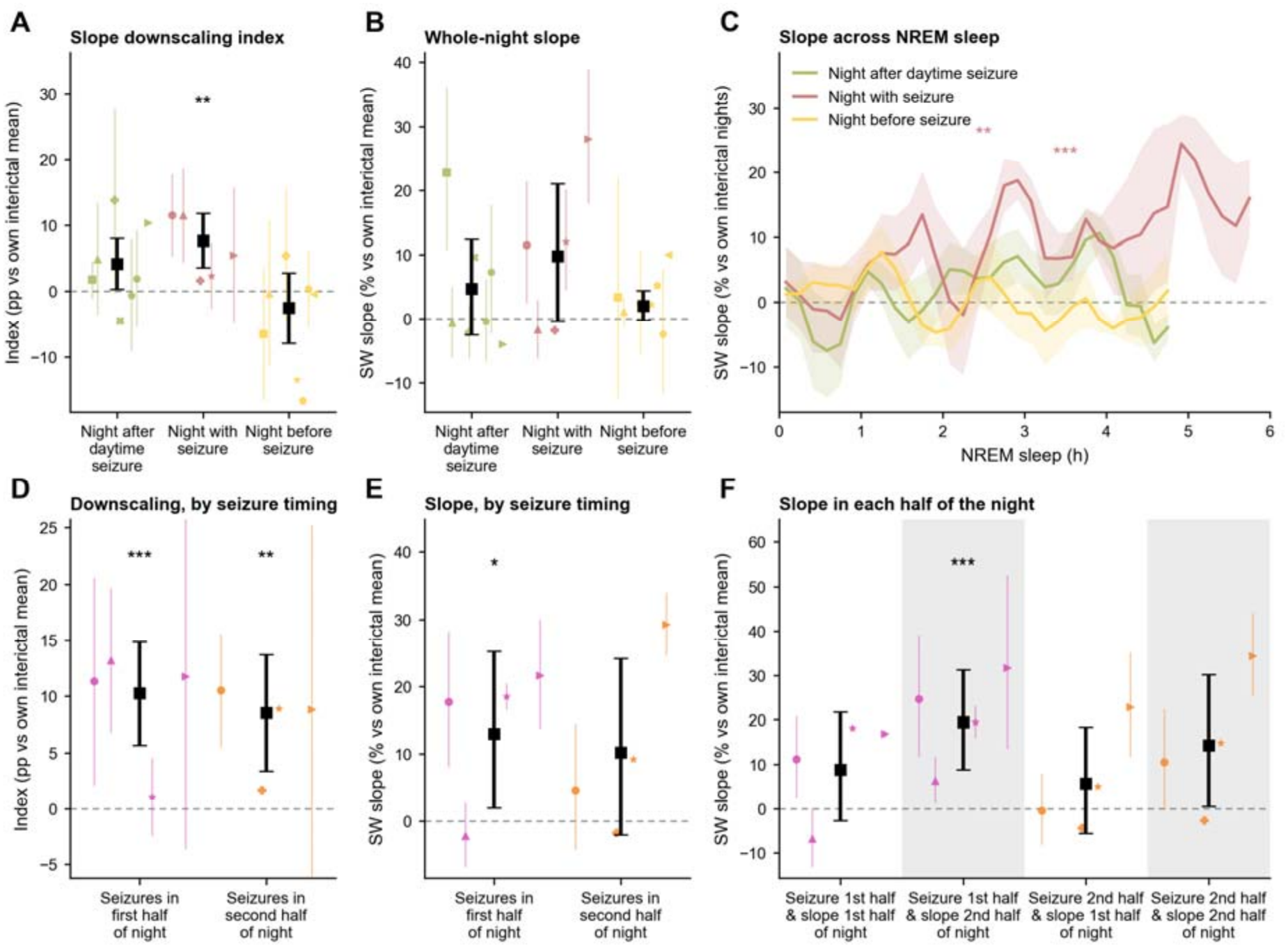
Slow-wave measures by seizure timing relative to interictal nights. Values are expressed relative to each patient’s own interictal mean (dashed line, zero). (A–C) Nights after a daytime seizure (green, 40 nights, 7 patients), nights with a seizure during the sleep period (pink, 31 nights, 5 patients), and nights before a seizure (yellow, 30 nights, 7 patients), as defined in Figure 1D. (A) Slope downscaling index, expressed as a percentage-point difference. (B) Whole-night mean slow-wave (SW) slope, expressed as percentage difference. (C) SW slope across cumulative NREM (N2 + N3) sleep, expressed as percentage difference from the same patient’s interictal value at the corresponding NREM time. Patient-level trajectories were calculated in 10-min bins and smoothed with a 30-min running mean. Lines and bands show the mean ± SEM across patients. Color-matched asterisks indicate significant hourly differences from interictal nights. (D–F) Nights with seizures exclusively in the first half (pink, 13 nights, 4 patients) or second half (orange, 7 nights, 4 patients) of the sleep period, divided at its clock-time midpoint. Nights with seizures in both halves are omitted. (D) Slope downscaling index. (E) Whole-night mean SW slope. (F) SW slope in each half, relative to the corresponding interictal half. Shading identifies second-half estimates. In A, B, and D–F, symbols show patient means and bars show between-night SDs. Black squares show model estimates with 95% confidence intervals. Analyses used night-level linear mixed-effects models with patient-specific random intercepts and slopes. Hourly comparisons in C used the same approach. SW slope was tested on a log scale. The hour following each seizure was excluded from SW analyses. P values were adjusted using the Benjamini–Hochberg procedure separately across six comparisons in A–B, 15 in C, and eight in D–F. One, two and three asterisks indicate q < .05, q < .01 and q < .001, respectively.

Downscaling was attenuated on nights with seizures confined to the first half (+10.3 pp, 13 nights, four patients, q < .001) or second half (+8.5 pp, seven nights, four patients, q = .003, Figure 4D). Whole-night slope was higher on nights with first-half seizures (+13.0%, q = .039) and showed a similar estimate on nights with second-half seizures (+10.3%, q = .14, Figure 4E). After first-half seizures, mean slope was 19.5% higher in the second half than in the corresponding interictal half (q < .001) and 8.9% higher in the first (q = .16). On nights with second-half seizures, the corresponding differences were +14.4% (q = .068) and +5.7% (q = .34, Figure 4F).

Extending the postictal exclusion from 1 h to 2 or 3 h yielded similar estimates of the difference in downscaling (+7.2 and +9.9 pp), but neither remained significant after correction. The second-half slope increase after first-half seizures remained significant (Figures S10–S12). When halves contained equal amounts of N2 + N3 sleep, the difference in downscaling was +6.9 pp for nights with seizures during the sleep period (q < .001, Figure S13).

Downscaling did not differ significantly after seizures in the 8 h before sleep onset (+4.2 pp, 40 nights, seven patients, q = .098) or before seizures in the 8 h after awakening (−2.5 pp, 30 nights, seven patients, q ≥ .12). Pooling nights with seizures before or during the sleep period, including nights with both, yielded 81 nights eligible for slow-wave analysis in nine patients. Mean slope was higher (+8.0%, q = .049) and downscaling weaker (+4.7 pp, q = .038). No significant differences were detected on adjacent preictal or postictal nights (Figure S1).

Sleep architecture did not differ significantly on nights with seizures during the sleep period (all q ≥ .23), although estimated REM duration was approximately one-fifth lower. After seizures before sleep onset (44 nights, seven patients), N3 duration was 14% shorter (q = .013, six of seven patients) and the decline in N3 proportion was 6.6 pp smaller (q = .005, four of seven patients). No significant differences were detected on nights preceding a seizure within 8 h of awakening (32 nights, seven patients, Figure S14).

### History of FBTCS

On nights with seizures before or during the sleep period, mean slope increased by 15.5% in patients with a history of FBTCS (41 nights, five patients, q < .001) and changed by −0.2% in those without (40 nights, four patients, q = .92). The model-estimated interaction was 14.8% (q < .001, Figure 5A). Every patient in the first group had a larger mean change than every patient in the second (Mann–Whitney p = .016). Changes in downscaling did not differ significantly by FBTCS history (Figure 5B). Interictal downscaling was attenuated relative to controls in both groups (+18.2 and +9.8 pp, respectively), with no significant difference between patient groups (q = .13, Figure 5C).

**Figure 5.**
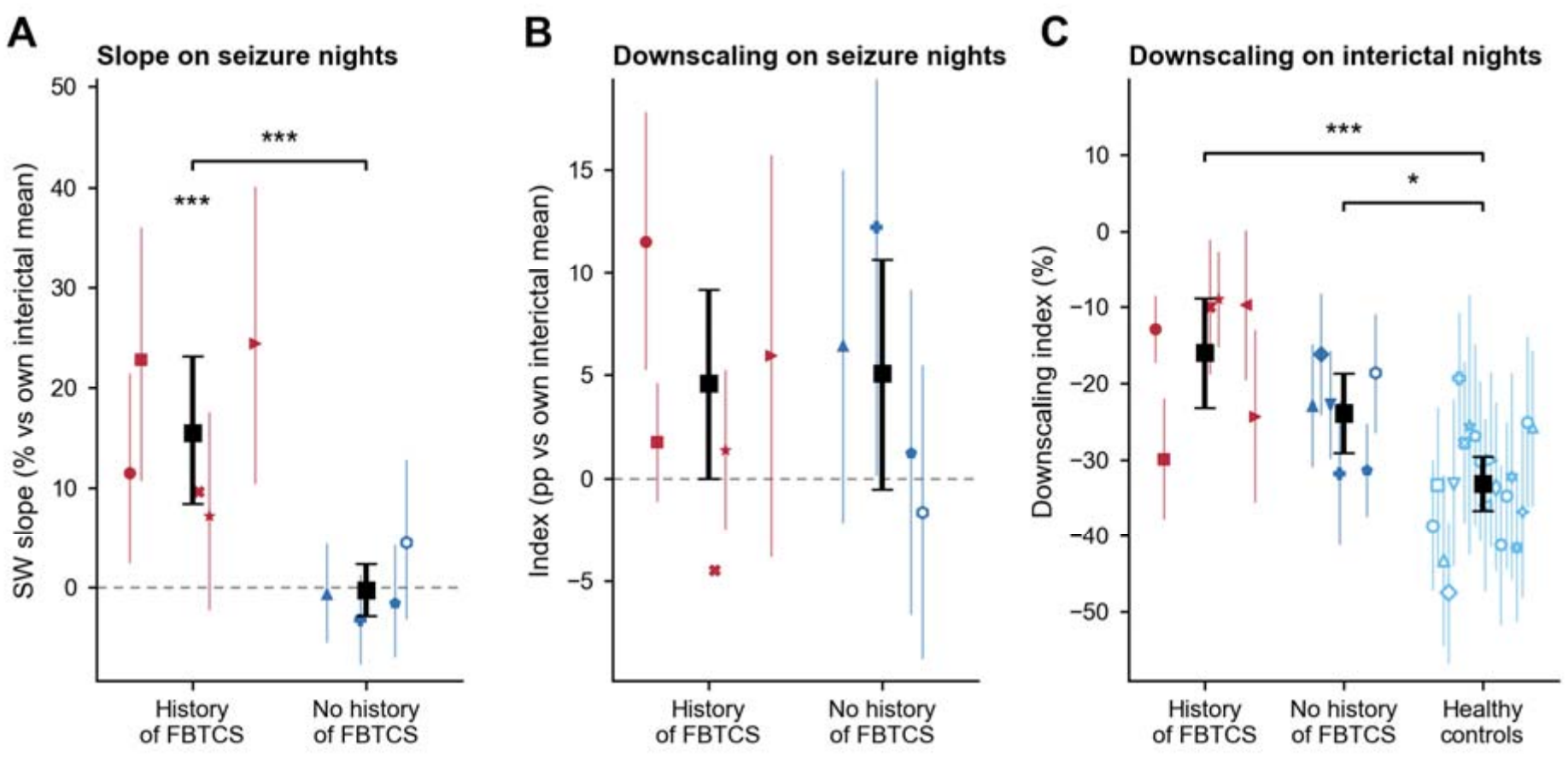
Slow-wave measures by history of focal to bilateral tonic–clonic seizures. Six patients had a documented history of focal to bilateral tonic–clonic seizures (FBTCS) and six did not. The hollow dark-blue symbol marks the patient with uncertain seizure type, who was included in the group without a documented FBTCS history. Symbols show each subject’s mean across nights, and bars show the SD across those nights. The patient with a single seizure night has no bar. Black squares show model estimates with 95% CIs. (A, B) Change on seizure-associated nights relative to the patient’s own interictal mean (dashed line) in whole-night mean SW slope (A) and slope downscaling index (B). Seizure-associated nights had a seizure in the 8 h before sleep onset or during the sleep period, including nights with both. The FBTCS-history group contributed 5 patients and 41 nights, and the group without FBTCS in the history contributed 4 patients and 40 nights. Slow waves in the hour after each seizure were excluded. (C) Downscaling index on interictal nights, with healthy controls (hollow light-blue symbols, 20 participants) as a separate column. In A and B, each group’s change was estimated with a night-level linear mixed-effects model with a random intercept and slope per patient. Slope was tested on a logarithmic scale. The difference between groups was tested as the interaction between seizure night and FBTCS history. Asterisks above a column compare seizure with interictal nights, and brackets compare the two groups. In C, groups were compared pairwise with linear mixed-effects models with a random intercept per participant and age as a covariate. Estimates and symbols are shown at the mean age of 38 years. P values were corrected with the Benjamini–Hochberg procedure across the nine model tests of the figure. *q < .05, ***q < .001.

Excluding the patient with uncertain seizure type yielded a similar slope interaction (17.1%, p < .001, Figure S15). Seizure timing differed between groups. Restriction to nights with seizures only during the sleep period yielded changes of +17.4% in three patients with an FBTCS history (24 nights) and −1.7% in two without (seven nights). The model interaction was 23.6% (nominal p < .001), but the corresponding patient-level comparison yielded p = .20 (Figure S16). Adjustment for total seizure duration in the subset with complete data (56 nights, eight patients) yielded an interaction of 15.9% (p = .002, Figure S17).

## Discussion

Repeated recordings at home with sqEEG devices revealed a smaller overnight decline in slow-wave slope in adults with focal epilepsy than in healthy controls. This difference was evident on interictal nights and persisted in age-matched and participant-level analyses. Whole-night durations of the major sleep stages were similar, yet patients spent more time awake after sleep onset and showed smaller changes in N3 and REM proportions across the night. Within patients, seizures during the main sleep period were associated with further attenuation of downscaling.

### Attenuated downscaling on interictal nights

The sqEEG recordings allowed us to estimate habitual overnight changes across a mean of 57 interictal nights per patient and 341 nights per control. The SD of the downscaling index across control nights was of a similar order to the between-group difference. A single night can therefore give an imprecise estimate of an individual’s usual decline. Prolonged monitoring also allowed us to separate nights remote from detected seizures from those immediately surrounding seizures in the same patients.

Attenuated downscaling has been described in children with epileptic encephalopathy and marked spike-wave activation during sleep.^30^ In adults with focal epilepsy, an intracranial study reported a smaller overnight decline in slow-wave activity near the seizure onset zone than in more distant regions.^31^ Previous scalp EEG studies in focal epilepsy found no clear group-level difference in the overnight decline, although frequent epileptiform discharges were associated with reduced downscaling.^6,32,33^ Placing the electrodes near the presumed seizure onset zone may have made our recordings more sensitive to local changes than scalp averages, and repeated sampling increased precision.

The change in mean slow-wave slope across the night partly reflects changing sleep-stage composition. N3 waves are typically steeper than N2 waves, and N3 predominates earlier in sleep.^4^ In patients, N3 was less concentrated in the first half of the night and the N3-to-N2 slope ratio was smaller. A smaller slope contrast could also make the overall index less sensitive to variation across nights in N3 timing. The difference in downscaling within N3 suggests that stage composition alone may not account for the overall finding.

The flatter overnight profile is compatible with either less accumulation of sleep pressure during wakefulness or less complete dissipation during sleep. Medication and daytime naps could influence the former. Interictal epileptiform discharges could contribute to the latter.^6^ The recordings do not distinguish these mechanisms.

### Changes around seizures

The further attenuation of overnight downscaling on seizure-associated nights raises the possibility that seizures impose an additional homeostatic burden on the brain. Intracranial recordings have shown increases in slow-wave power and slope after seizures,^17^ and experimental studies have linked local slow-wave activity to prior cortical engagement.^34^ Seizures may therefore act as a potent activator of the recruited cortical networks, generating a localized increase in sleep need that counteracts the normal overnight decline in slow-wave slope. In our data, second-half slope remained elevated after first-half seizures even when the first 2 or 3 h after each seizure were excluded, although the whole-night downscaling contrast was less precise under these longer exclusions. If seizures had only delayed the overnight decline, the difference from interictal nights should shrink late in the night, as the interictal decline levels off, and it did not shrink in the last NREM hours.

The larger seizure-related rise in slope in patients with a history of FBTCS fits this assumption, since these seizures engage wider networks, even when they do not evolve to bilateral tonic-clonic seizures. The difference of slow wave response in seizure nights between two groups was not explained by seizure duration: seizures were not significantly longer in these patients, the difference persisted after adjustment for duration and among seizures of similar length, and within patients longer seizures were not followed by a larger rise in slope. The larger response therefore appears to reflect a property of patients with this history, rather than the length or spread of the individual seizure. Seizure timing differed between the groups, with more seizures during sleep in patients with an FBTCS history, but the difference was also present when only nights with seizures during sleep were compared. The attenuation of downscaling, by contrast, did not differ between these groups, suggesting that FBTCS history relates to the magnitude of the slow-wave response rather than to its dynamics across the night. Because patients were grouped by clinical history rather than by the type of seizure on a given night, and the comparison rests on nine patients, this interpretation is tentative. Whether the slow-wave response to an individual seizure reflects its propagation pattern, and whether it relates to the risk associated with FBTCS,^26,27^ should be tested in larger cohorts with seizure-level classification

### Sleep architecture

The increase in WASO agrees with earlier reports of sleep fragmentation.^10,11^ Whole-night stage durations alone would have missed the smaller decline in N3 and smaller rise in REM proportion. The attenuated decline in N3 parallels the flatter slow-wave slope trajectory.

Studies in epilepsy monitoring units have reported shorter REM sleep after seizures.^35,36^ Our estimated reduction in REM on nights with seizures during the sleep period was substantial but imprecise, with only five patients contributing. Differences in medication withdrawal and seizure clustering between monitoring units and home recordings could influence the comparison. Shorter N3 duration following seizures before sleep onset is consistent with earlier findings after daytime generalized seizures.^37^

### Strengths and limitations

In our study, the same device and validated sleep-staging algorithm were used in both groups.^22^ Repeated observations enabled within-patient comparisons, reducing confounding by stable individual characteristics. The relatively small number of participants limits inference, particularly for seizure timing and FBTCS history. The large number of nights improves individual estimates but cannot substitute for more independent participants. We therefore interpret the seizure analyses as exploratory.

The groups differed in age, recording span, lead placement and daily coverage. Sensitivity analyses addressed age and recording length, but residual confounding remains possible. Patients recorded throughout the day, whereas controls recorded only around bedtime, precluding comparable assessment of naps. Different recording schedules also necessitated different completeness criteria. Missed seizures during recording gaps or outside the sampled region could have led to misclassification of some nights. Changes in medication and interictal epileptiform activity may also have influenced the observed differences. A single regional montage cannot establish the spatial extent of the findings, and most patients had temporal lobe epilepsy.

Repeated measurements could help assess the effects of sleep interventions or treatment changes within individuals. Pairing these recordings with cognitive testing would clarify whether the observed differences have functional consequences.^6^

## Conclusions

Impaired sleep homeostasis is a persistent interictal feature of focal epilepsy. On interictal nights, overnight slow-wave downscaling was attenuated compared with healthy controls and stable across nights. N3 and REM sleep were redistributed across the night although whole-night sleep stage durations were normal. This suggests that disturbed sleep may reflect the epileptic condition itself rather than the aftermath of individual seizures. In exploratory analyses, seizures during sleep weakened downscaling further. Ultra-long-term home sqEEG can measure these changes night by night alongside seizures, providing an objective measure of sleep that could complement seizure counts in clinical care and in trials of sleep-targeted interventions.

## Data Availability

The datasets generated and/or analyzed during the current study - specifically de-identified participant-level analysis datasets used to support the published findings - will be available upon reasonable request

## Notes

### Competing Interest Statement

Jonas Duun-Henriksen is the employee of UNEEG Medical A/S, which manufactured the subcutaneous EEG device used in this study. Jonas Duun-Henriksen holds shares in UNEEG Medical A/S. All other authors declare no competing interests. Unrelated to the topic of the present work, Birgit Frauscher has received speaker honoraria from Natus and Neuropace and served in the advisory board of Jazz, Xenon and Natus.

### Author Declarations

The Scientific Ethics Committee of Region Zealand, Denmark, gave ethical approval for this work (SJ-778 and SJ-861). Informed consent was obtained from all participants.

### Funding

- Filadelfia Research Fund: Grant F2024.04
- Duke University funding

