## Supporting Information for "Ultra-long-term subcutaneous electroencephalography reveals abnormal sleep architecture and sleep homeostasis in focal epilepsy"

Zhu et al. / Supporting information

### Appendix S1. Supplementary Methods

#### Main sleep period and recording quality

Patients were instructed to disconnect the device only for charging. Healthy controls generally began recording 11–26 min before sleep onset and stopped 7–17 min after final awakening. Recording clocks followed local time. We excluded nights containing a daylight-saving transition because one hour was missing or duplicated. Epochs without a signal were marked as unrecorded.

The sleep detector distinguished the main sleep period from naps and isolated sleep bouts. Wake periods lasting up to 2 h were included in the ongoing sleep period. Longer wake periods ended it. Sleep onset required sustained sleep over the following 40 min. Sleep after a wake period was considered a continuation if sustained over the following 60 min.

For date assignment, the nighttime interval ran from 17:00 to 15:00 the following day. For example, sleep from 04:00 to 13:00 on the 24th was assigned to the night of the 23rd. The detector preferentially selected a sleep period containing at least 3 h of sleep, with at least 60% of sleep falling in this interval. If no candidate met both criteria, it selected the longest sleep bout associated with that night.

For each participant, we defined the habitual sleep interval using the median onset and offset of main sleep periods on well-recorded nights. In patients, gaps were disqualifying if they were long enough to account for the observed short total sleep time. The aim was to retain genuinely short, fully recorded sleep periods. In controls, we excluded nights with more than 90 min of interruptions within the habitual interval or with sleep extending to within 1 min of the recording start or end.

#### Seizure timing and sleep-stage distributions

In the pooled analyses in Figure 5 and Figure S1, seizure-associated nights included a seizure in the 8 h before sleep onset, during the main sleep period, or both. For the adjacent-night analysis, preictal nights were followed by a seizure between final awakening and 36 h after sleep onset, with no seizure before or during the sleep period. Postictal nights followed a seizure 8–36 h before sleep onset. Nights meeting both preictal and postictal criteria were excluded from those comparisons.

For the quarter-wise profiles we divided the main sleep period into four equal clock-time intervals and calculated each stage’s share of sleep within each interval. Quarters with less than 10 min of sleep were omitted. The quarter-wise profiles were descriptive.

#### Signal processing and analysis

#### Slow-wave detection

The distal and proximal contacts were referenced to the central contact (D–C and P–C). We assessed artifacts in 3-s epochs on both recorded channels. We rejected an epoch if either channel exceeded an absolute amplitude of 115 µV, showed a flat signal ($SD < 0.2$ µV for at least 0.5 s), or showed muscle activity. We defined muscle activity as 20–30 Hz power more than 3 SD above that of clean NREM epochs within ±10 min. When too few nearby clean epochs were available, we used clean NREM epochs from the whole night.

Slow-wave analyses required a regular main sleep period, at least 30 min of N2 and N3 sleep, and detectable slow waves. We subtracted P–C from D–C and filtered the resulting D–P derivation at 0.5–4 Hz.

We detected negative half-waves between successive zero crossings without an amplitude threshold. Stage-specific downscaling indices required at least 300 waves of the relevant stage in each half.

We expressed slope in each 10-min bin of cumulative N2 + N3 sleep relative to the participant’s whole-night mean for the between-group comparison. Within patients, we compared slopes with the interictal value at the corresponding NREM time. Hourly tests were performed separately. The alternative division into halves containing equal amounts of N2 + N3 sleep retained the original clock-time classification of seizure timing (Figure S13).

#### Statistical models and sensitivity analyses

Each model was fitted using five optimizers (L-BFGS, Powell, BFGS, conjugate gradient and Nelder–Mead). We retained the fit with the highest restricted likelihood, including solutions with zero random-slope variance. If the random-slope model could not be fitted, we used a random-intercept model. If neither mixed model could be fitted, we used ordinary least squares with standard errors clustered by participant.

For each seizure category, we compared eligible nights with the same patients’ interictal nights. The fixed effect coded interictal nights as 0 and the category under study as 1. We estimated changes separately within each FBTCS-history group and tested their difference using the interaction term in a joint model. Between-group durations were analyzed in minutes. See Figure S7 for definitions of the variability measures and Figures S3, S5 and S8 for the analyses based on participant means.

The main analysis excluded slow waves in the first hour after each seizure. This excluded 17% and 18% of N2 + N3 sleep in the first and second halves of nights with seizures during the sleep period. Exclusion windows of 2 h removed 31% and 35%, and windows of 3 h removed 39% and 49%, respectively. Figures S10–S12 show results without postictal exclusion and with the two longer exclusions. The same multiple-testing corrections were used as in Figure 4.

### Figure S1. Sleep architecture and slow waves on nights around seizures

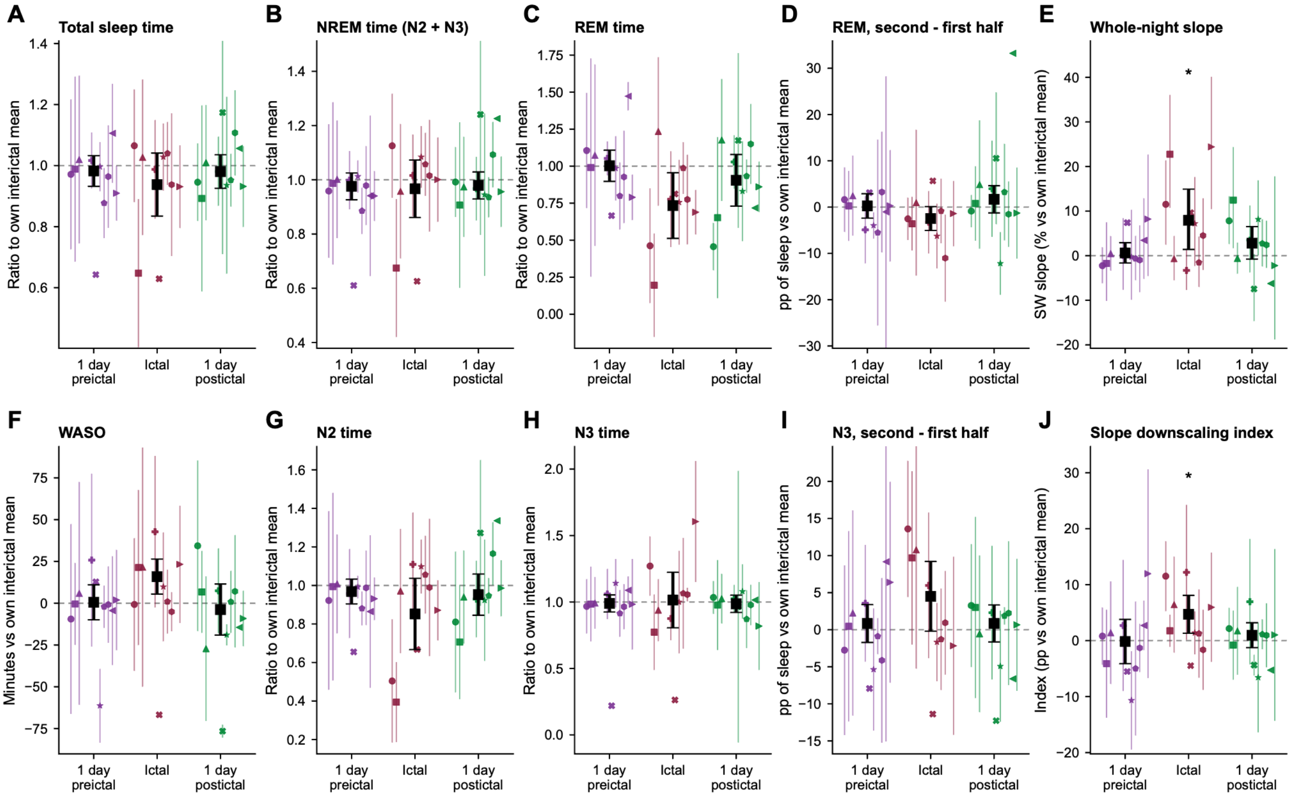


Preictal nights (purple, 89 nights, 10 patients), seizure-associated nights (dark red, 87 nights, 9 patients) and postictal nights (green, 87 nights, 10 patients) are each shown relative to the same patient's interictal mean (dashed line). Preictal nights were followed by a seizure between waking and 36 h after sleep onset, with no seizure before or during the sleep period. Seizure-associated nights had a seizure in the 8 h before sleep onset or during the sleep period, including nights with both. Postictal nights followed a seizure 8–36 h before sleep onset. Nights that were both preictal and postictal were excluded. (A–D, F–I) Sleep-architecture measures, as in Figure S1. (E) Whole-night mean SW slope, as percentage change. (J) Slope downscaling index, as a percentage-point difference. Positive values indicate weaker downscaling. The slow-wave analyses included 86 preictal, 81 seizure-associated and 85 postictal nights. Symbols show patient means and bars show the SD across nights. Black squares show model estimates with 95% CIs. Comparisons used night-level linear mixed-effects models with a random intercept and a random slope for night category per patient. Slope was tested on a logarithmic scale, and slow waves in the hour after each seizure were excluded. P values were corrected with the Benjamini–Hochberg procedure across the 24 sleep-architecture tests and, separately, across the six slow-wave tests in E and J. *$q < .05$.

### Figure S2. Interictal sleep architecture in eight age-matched pairs

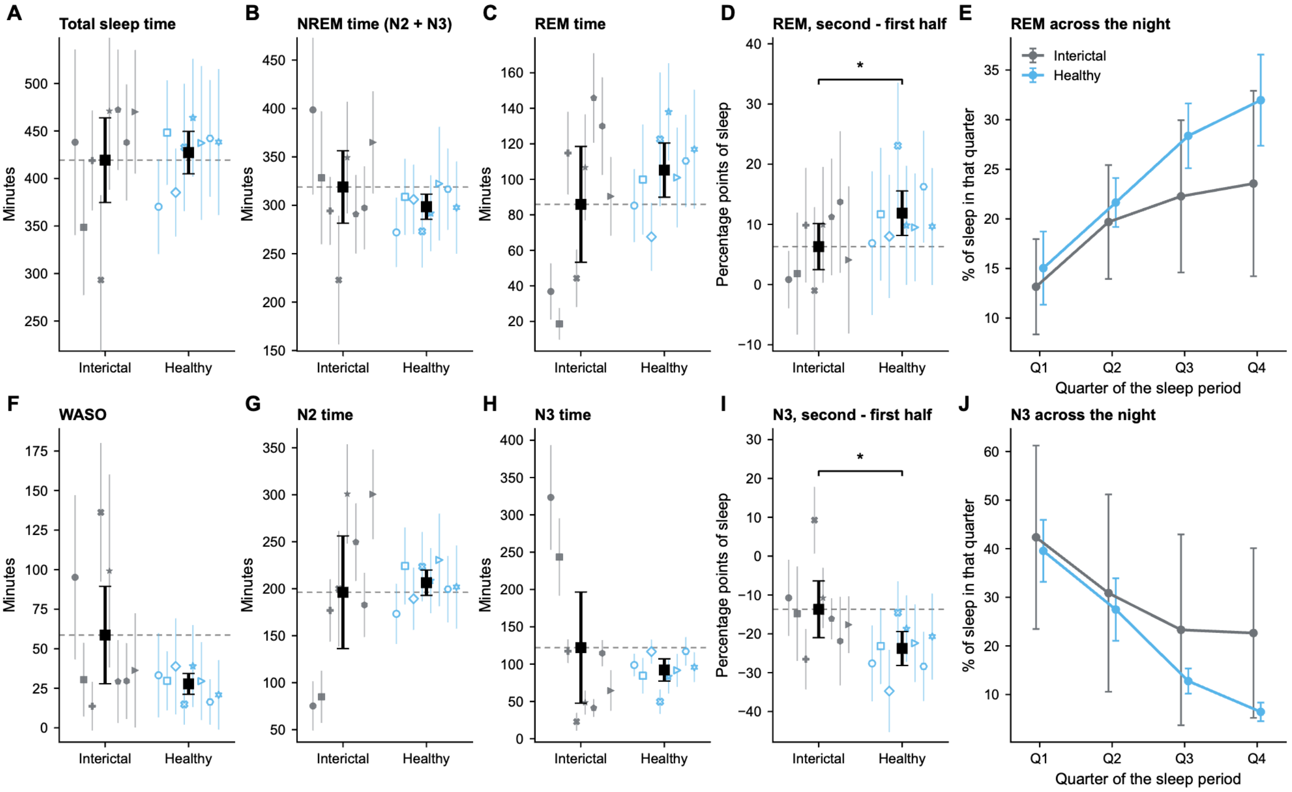


The comparisons of Figure 2 were repeated in eight pairs of one patient and one healthy control whose ages differed by at most 5 years (mean age 44.6 years in patients and 44.0 years in controls, 6 women and 2 men in each group). Pairs were formed from age and sex alone, before any sleep measure was examined. Patients contributed 380 interictal nights and controls 2,862 nights. Because the groups did not differ in age, the night-level mixed-effects models of Figure 2 were fitted without the age covariate. Symbols, bars, estimates and panel arrangement are as in Figure 2. Asterisks mark uncorrected p values (*$p < .05$).

### Figure S3. Interictal sleep architecture using participant means

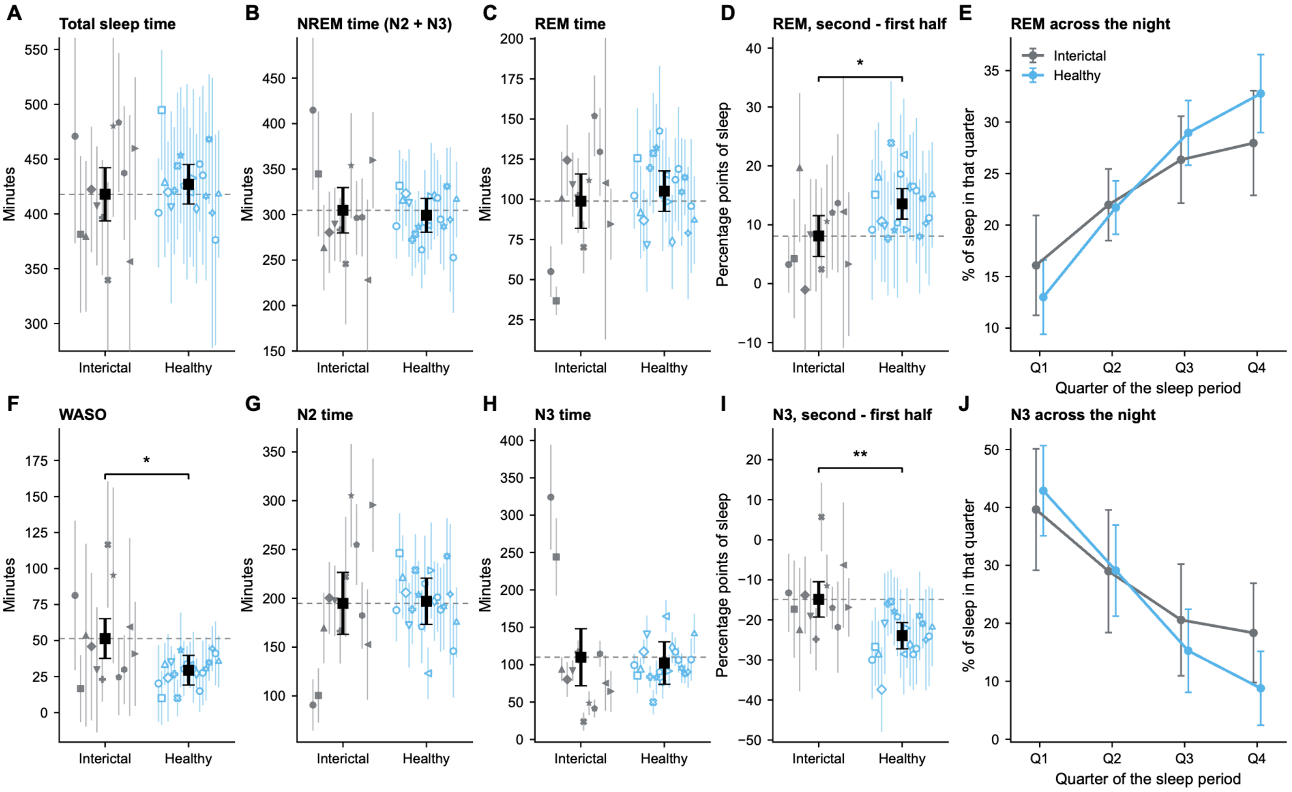


The comparisons of sleep architecture between patients' interictal nights and healthy controls in Figure 2 were repeated with each participant's mean as the unit of analysis. Symbols show participant means and bars show the SD across nights (filled for patients and hollow for controls). Participant means were compared between groups by ordinary least squares with age as a covariate. Black squares show estimates at the mean age of 38 years with 95% CIs, and the dashed line marks the patient-group estimate. Asterisks mark uncorrected p values (*$p < .05$, **$p < .01$).

### Figure S4. Interictal slow-wave measures in eight age-matched pairs

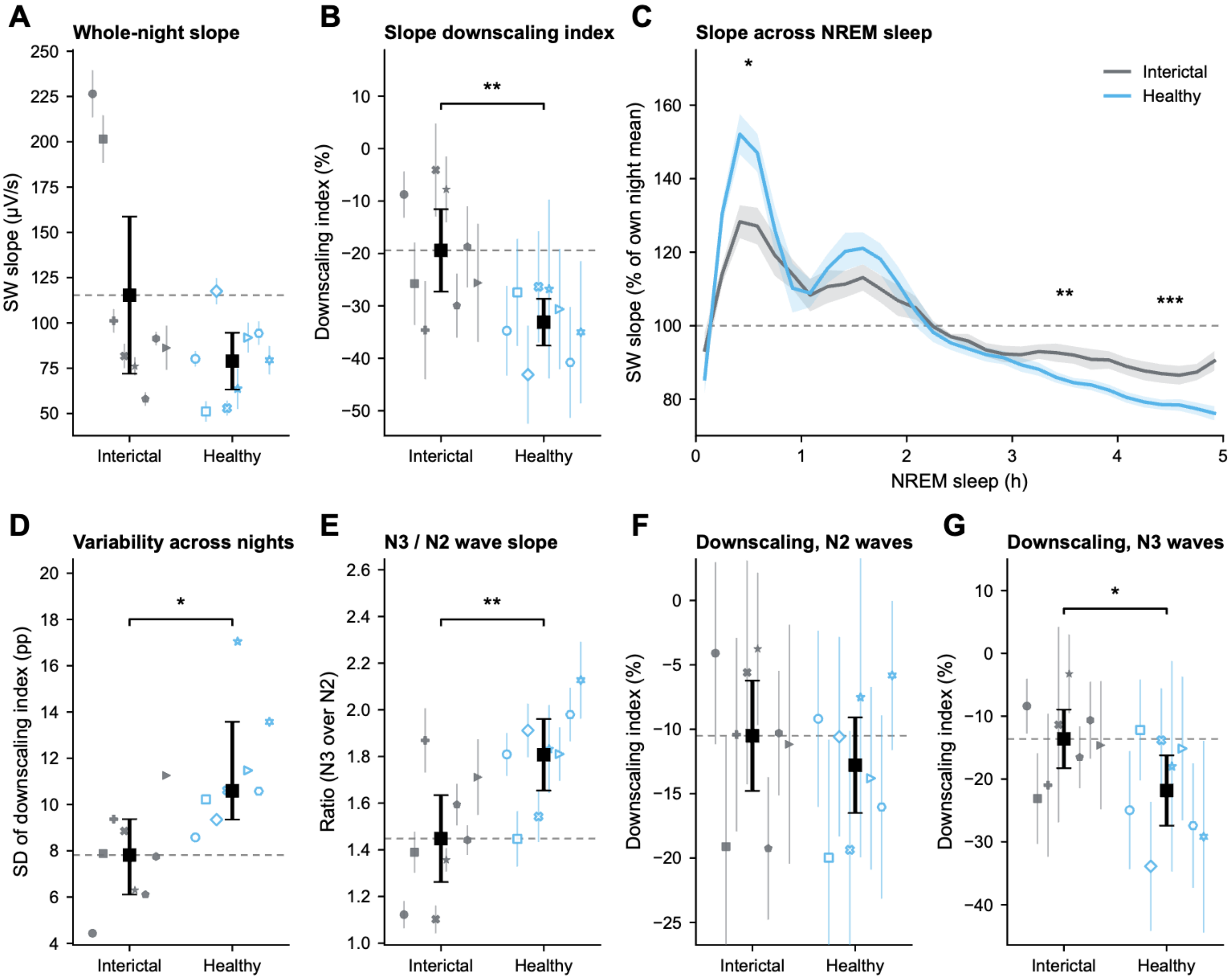


The comparisons of Figure 3 were repeated in the eight age-matched pairs of Figure S2 (373 patient nights and 2,855 control nights), with the mixed-effects models fitted without the age covariate. In D, the SD of the downscaling index across nights was compared between the two groups of eight with the Mann–Whitney U test. Symbols, estimates and panel arrangement are as in Figure 3. Asterisks mark uncorrected p values (*$p < .05$, **$p < .01$, ***$p < .001$).

### Figure S5. Interictal slow-wave measures using participant means

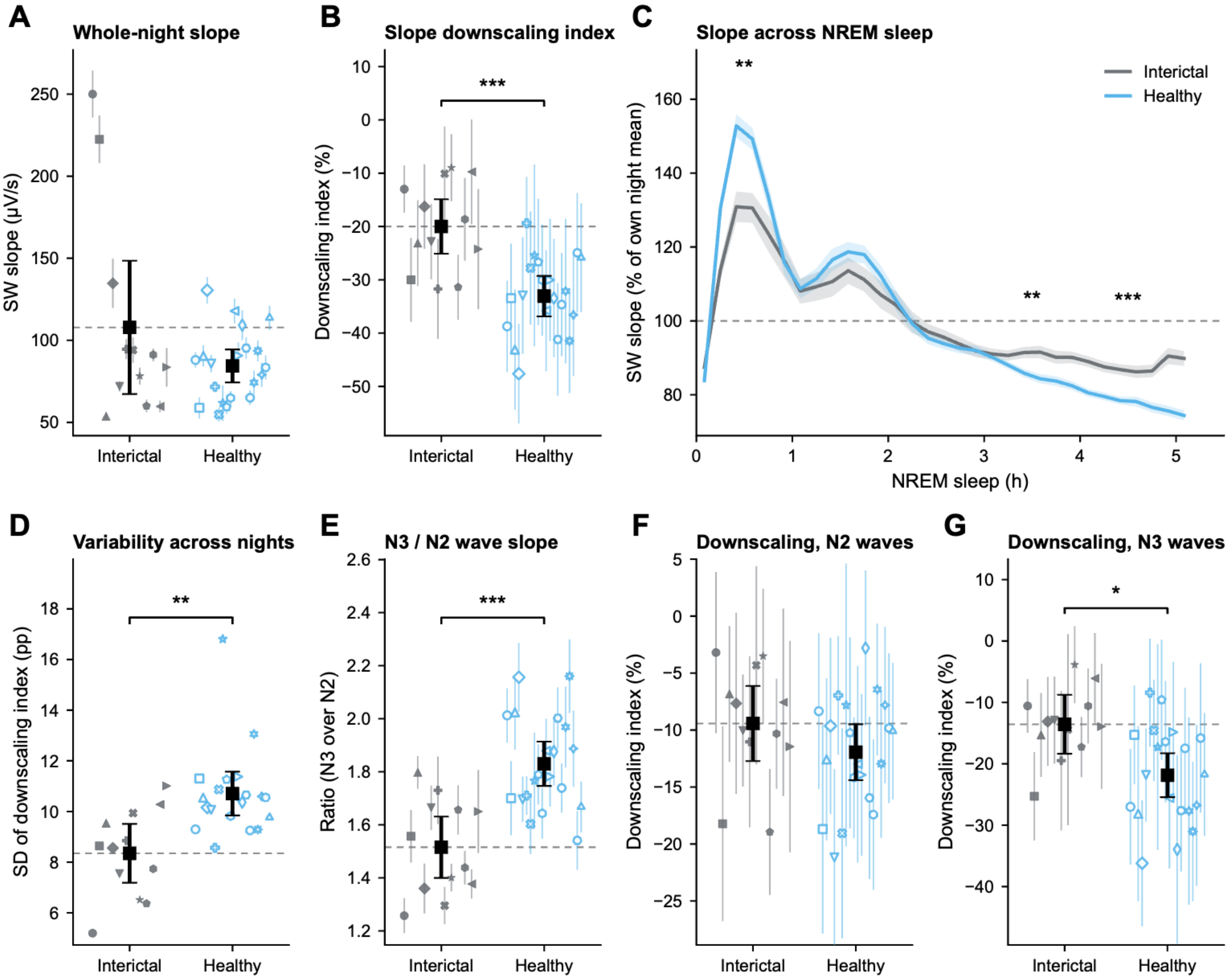


The slow-wave comparisons between patients' interictal nights and healthy controls in Figure 3 were repeated with each participant's mean as the unit of analysis. In A, B and E–G, participant means were compared by ordinary least squares with age as a covariate. Symbols, bars and black squares are as in Figure S3, and F and G include only nights with at least 300 waves of that stage in each half. In C, the same participant-level model was applied to each hour of NREM sleep. Panel D, the SD of the downscaling index across a participant's nights, already uses one value per participant and is identical to Figure 3D (linear regression on group and age, with symbols and estimates shown at 38 years). Asterisks mark uncorrected p values (*$p < .05$, **$p < .01$, ***$p < .001$).

$< .001$).

### Figure S6. Variability in downscaling with shorter control recordings

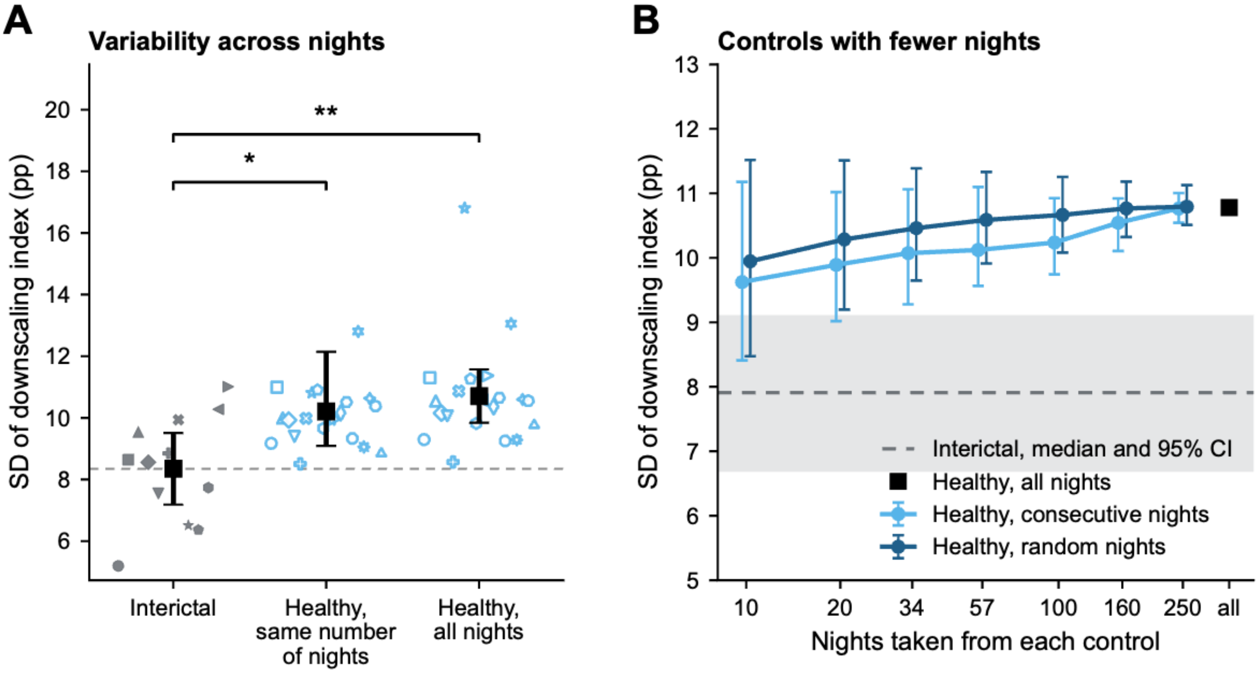


In each of 1,000 draws, every control was assigned the number of interictal nights of a randomly chosen patient (18–164 nights) and kept that many of their own nights, either as a run of consecutive nights at a random position in the recording or as nights chosen at random across it. (A) SD of the downscaling index across nights in patients' interictal nights (gray, 12 patients), in controls with as many nights as a patient (light blue, consecutive nights, each symbol showing the control’s median over the draws) and in controls with all their nights (blue, as in Figure 3D). Symbols are shown at the mean participant age of 38 years. Black squares show age-adjusted group estimates with 95% CIs, which for the shortened recordings cover both the draw of nights and resampling of participants. Groups were compared by linear regression of the SDs on group and age. For the shortened recordings, the reported values are the medians of the nominal p values over the draws. (B) Controls' median SD of the downscaling index against the number of nights taken from each control, for consecutive (light blue) and randomly chosen nights (dark blue), with 95% ranges over the draws. The black square shows controls with all their nights, and the gray band the patients' median with its 95% bootstrap CI. Panel B is not adjusted for age. Asterisks mark uncorrected p values (*$p < .05$, **$p < .01$).

### Figure S7. Variability across nights in patients and controls

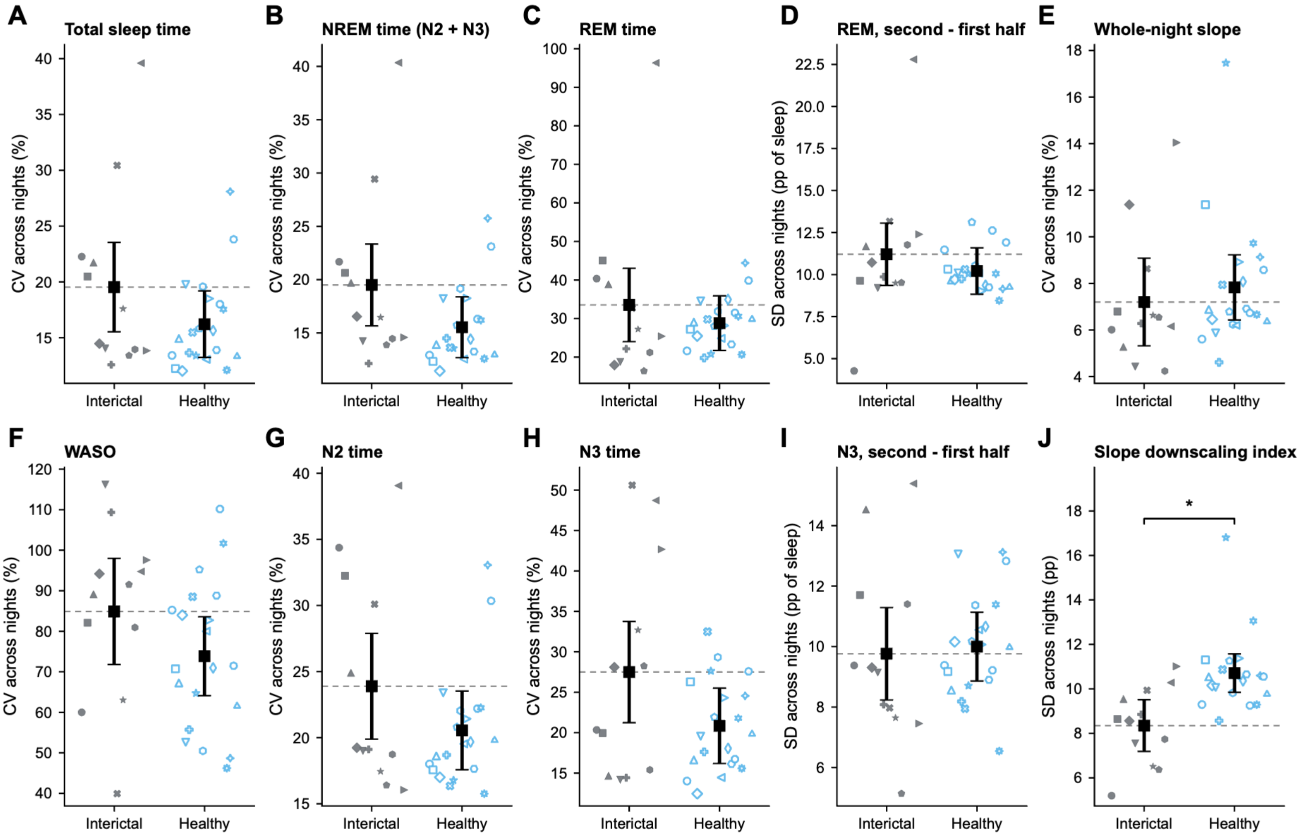


For each participant with at least five nights, variability was measured across interictal nights (patients) or across all nights (controls). The coefficient of variation was used for total sleep time (A), NREM (N2 + N3) time (B), REM time (C), whole-night slow-wave (SW) slope (E), WASO (F), N2 time (G) and N3 time (H). The SD in percentage points was used for the change in REM (D) and N3 (I) proportion between the halves of the sleep period, and the slope downscaling index (J, as in Figure 3D). Symbols show participants (filled gray for patients and hollow blue for controls), each shown at the mean participant age of 38 years. Black squares show age-adjusted group estimates with 95% confidence intervals, and dashed lines indicate the patient-group estimate. Groups were compared by linear regression of the participants' values on group and age (per decade). P values were adjusted with the Benjamini–Hochberg procedure across the ten measures. *$q < .05$.

### Figure S8. Seizure-associated changes using patient means

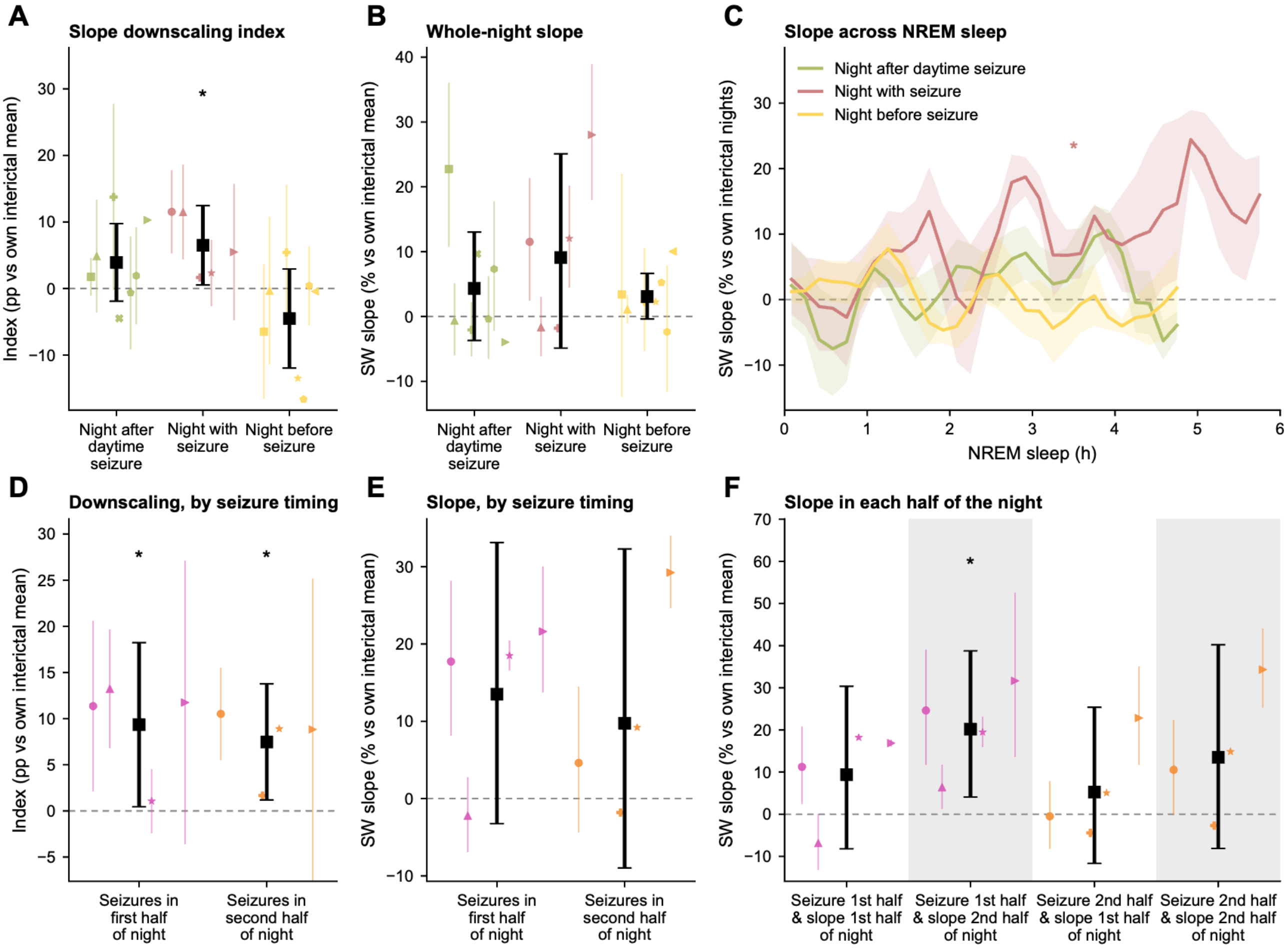


Seizure-related nights relative to each patient's interictal mean, as in Figure 4, with each patient's mean difference as the unit of analysis. Symbols show patient means and bars show the SD across nights. A one-sample t test compared the mean of the patient-level differences with zero. Black squares show the mean across patients with 95% CI. Asterisks mark uncorrected p values ($*p < .05$).

### Figure S9. Stage-specific slow-wave measures by seizure timing

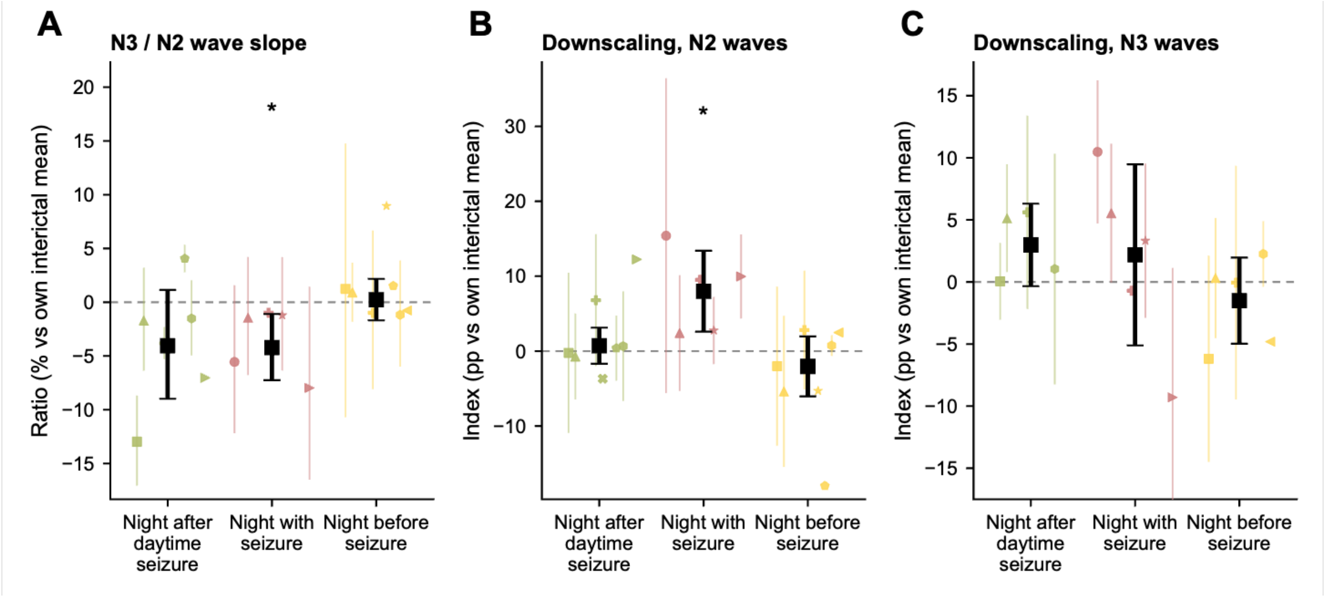


Nights after a daytime seizure (green), nights with a seizure during the sleep period (pink) and nights before a seizure (yellow) are each shown relative to the same patient's interictal mean (dashed line). (A) Ratio of the whole-night mean slope of N3 waves to that of N2 waves, as percentage change. (B, C) Downscaling index computed from N2 waves (B) or N3 waves (C) only, as a percentage-point difference. Positive values indicate weaker downscaling. Only nights with at least 300 waves of that stage in each half of the sleep period were included. Depending on the measure, 25–39 nights from 4–7 patients contributed to each category. Symbols show patient means and bars show the SD across nights. Black squares show model estimates with 95% CIs. Comparisons used night-level linear mixed-effects models with a random intercept and a random slope for night category per patient. The ratio in A was tested on a logarithmic scale, and slow waves in the hour after each seizure were excluded. P values were corrected with the Benjamini–Hochberg procedure across the nine tests (three measures × three categories). *$q < .05$.

### Figure S10. Slow-wave analyses without postictal exclusion

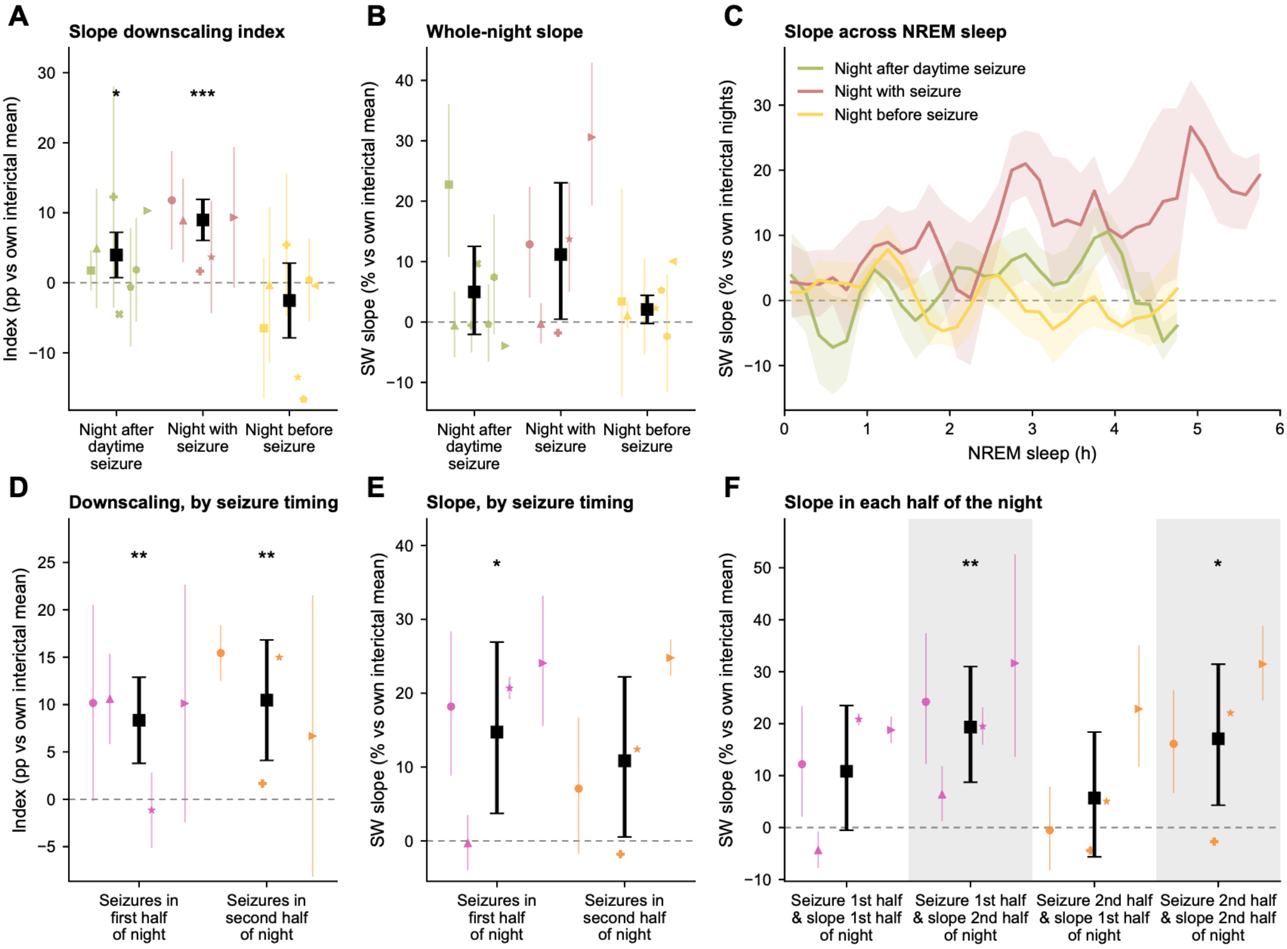


All panels of Figure 4 were recomputed without excluding postictal slow waves. (A) Slope downscaling index. (B) Whole-night mean SW slope. (C) SW slope across accumulated NREM sleep. (D, E) Downscaling index (D) and whole-night slope (E) on nights with seizures only in the first half or only in the second half of the night. (F) SW slope in each half of the night, relative to the patient's interictal mean for the same half. Night categories, models, symbols and corrections are as in Figure 4. *$q < .05$, **$q < .01$, ***$q < .001$.

### Figure S11. Slow-wave analyses with a 2-h postictal exclusion

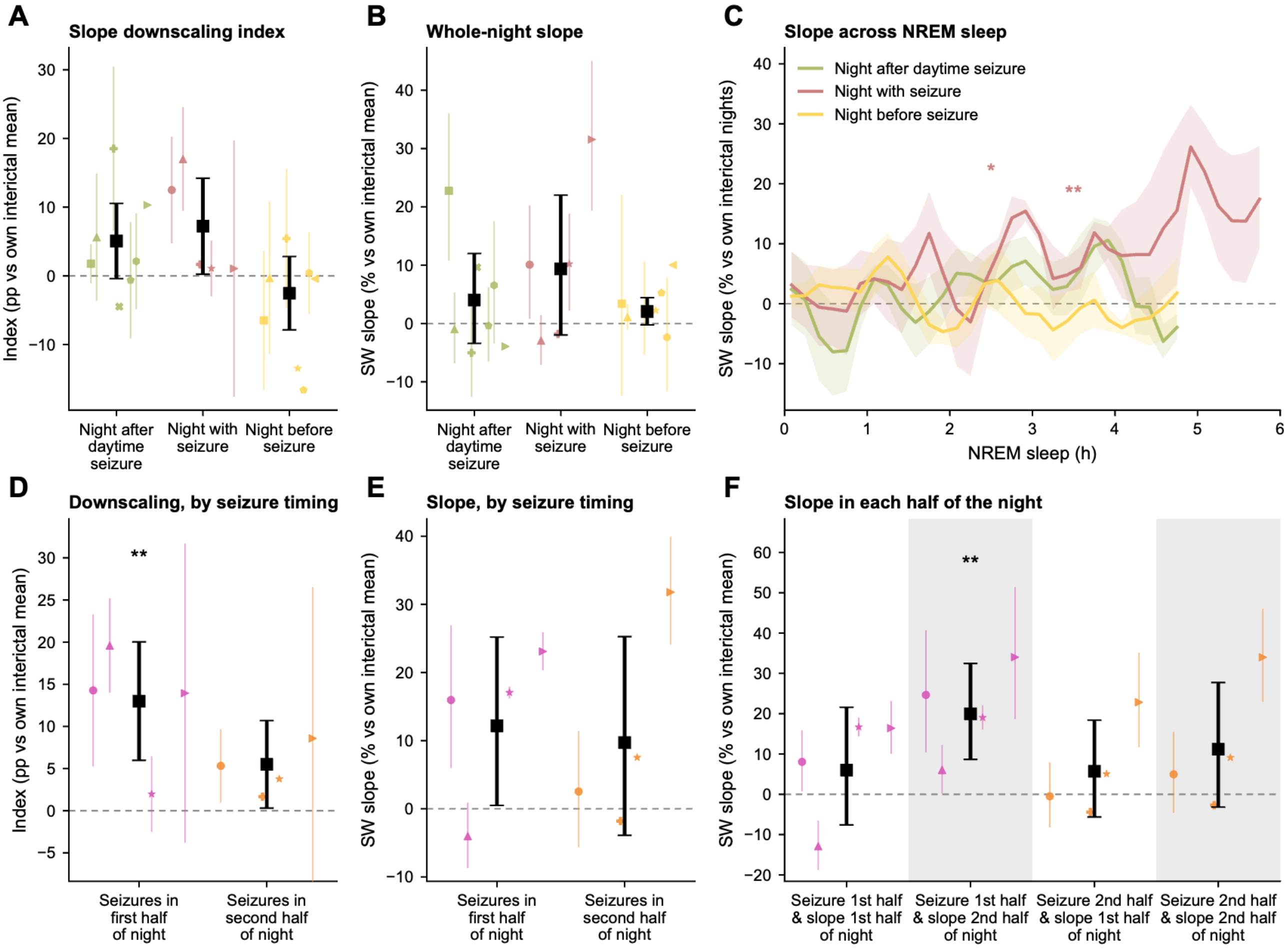



All panels of Figure 4 were recomputed with slow waves excluded in the 2 h after each seizure. Panels are arranged as in Figure 4. The longer exclusion left 30 nights with a seizure during the sleep period (31 in Figure 4) and 12 nights with seizures in the first half of the night (13 in Figure 4). Models, symbols and corrections are as in Figure 4. *$q < .05$, **$q < .01$.

### Figure S12. Slow-wave analyses with a 3-h postictal exclusion

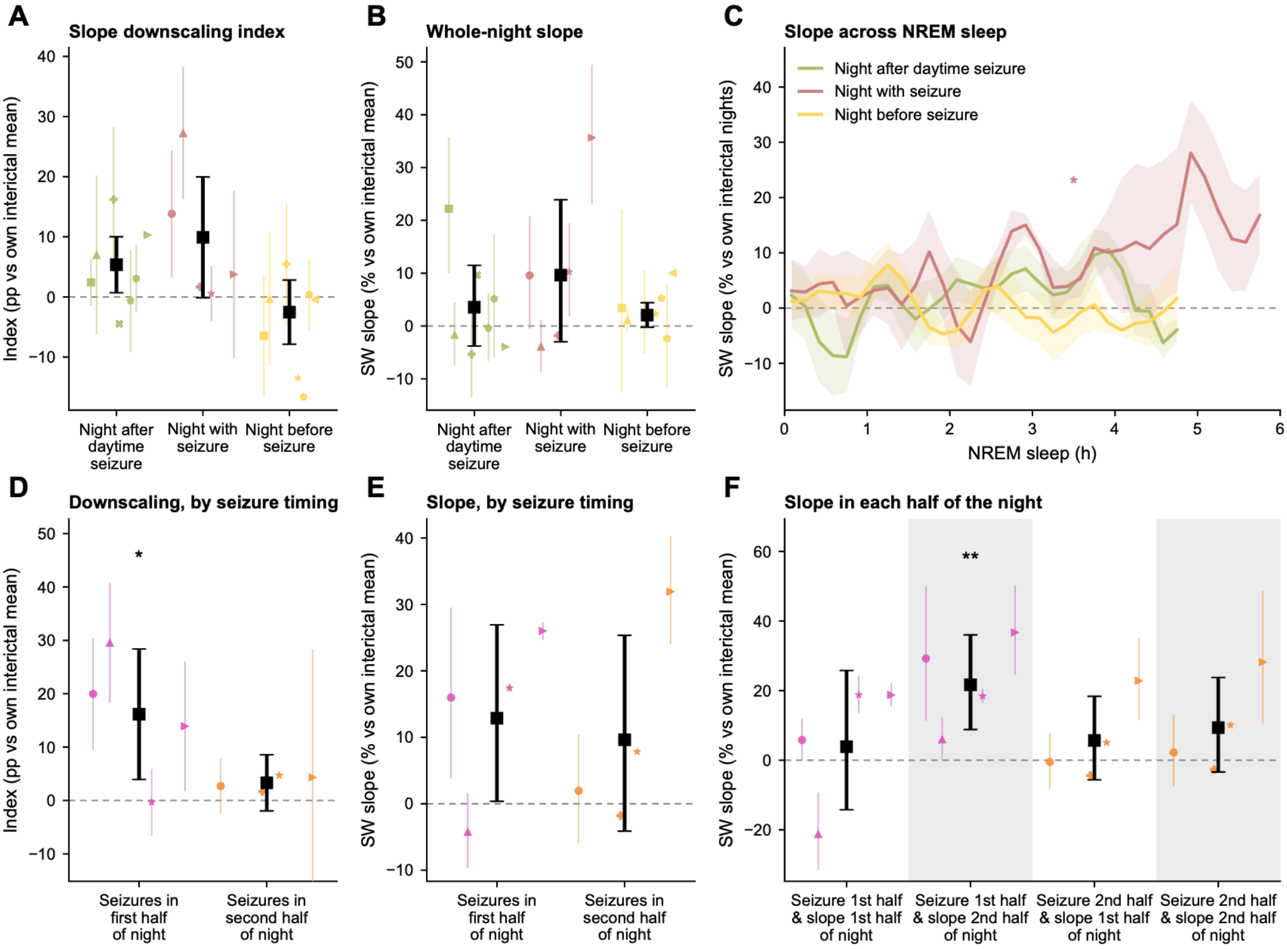


All panels of Figure 4 were recomputed with slow waves excluded in the 3 h after each seizure. Panels are arranged as in Figure 4. The longer exclusion left 28 nights with a seizure during the sleep period (31 in Figure 4) and 12 nights with seizures in the first half of the night (13 in Figure 4). Models, symbols and corrections are as in Figure 4. *$q < .05$, **$q < .01$.

### Figure S13. Downscaling with equal amounts of N2 + N3 sleep in each half

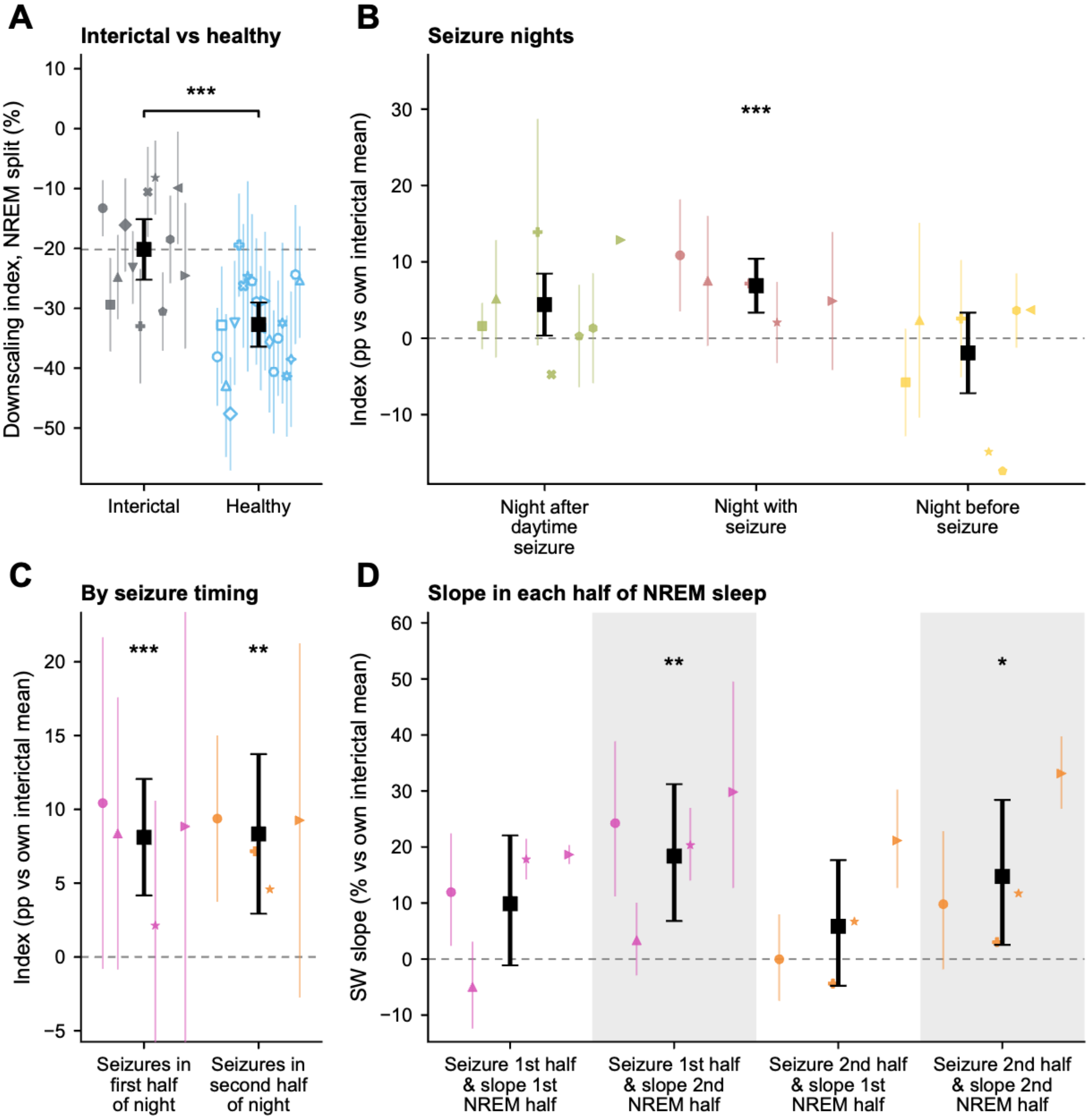



The analyses of Figures 3B and 4A, D and F were repeated with the night divided at the midpoint of accumulated NREM (N2 + N3) sleep instead of the clock-time midpoint of the sleep period, so that wake could not shift slow waves between the two halves. Slow waves, nights and postictal exclusions were otherwise those of Figures 3 and 4. Whole-night slope (Figure 4B and E) does not depend on the division and is not repeated. (A) Slope downscaling index on patients' interictal nights and in healthy controls, as in Figure 3B. Symbols show participant means and bars between-night SDs (hollow, controls, filled, patients). Black squares show age-adjusted group estimates with 95% CIs. Symbols and estimates are shown at the mean participant age of 38 years. (B) Downscaling index on nights after a daytime seizure, nights with a seizure during the sleep period and nights before a seizure, relative to the patient's own interictal mean (dashed line), as in Figure 4A. (C) Downscaling index on nights with seizures only in the first half or only in the second half of the night, as in Figure 4D. For this classification, halves were defined by clock time, as in Figure 4. (D) Slow-wave slope in the first and second halves of NREM sleep on the nights in C, each relative to the patient's interictal mean for the same half, as in Figure 4F. Shading identifies second-half estimates. In B–D, symbols show patient means and bars the SD across nights. Black squares show model estimates with 95% CIs. Models are as in Figures 3 and 4. Slope was tested on a logarithmic scale. P values were adjusted with the Benjamini–Hochberg procedure within the same families as in Figures 3 and 4 (C and D together, with Figure 4E). $*q < .05$, $**q < .01$, $***q < .001$.

### Figure S14. Sleep architecture by seizure timing

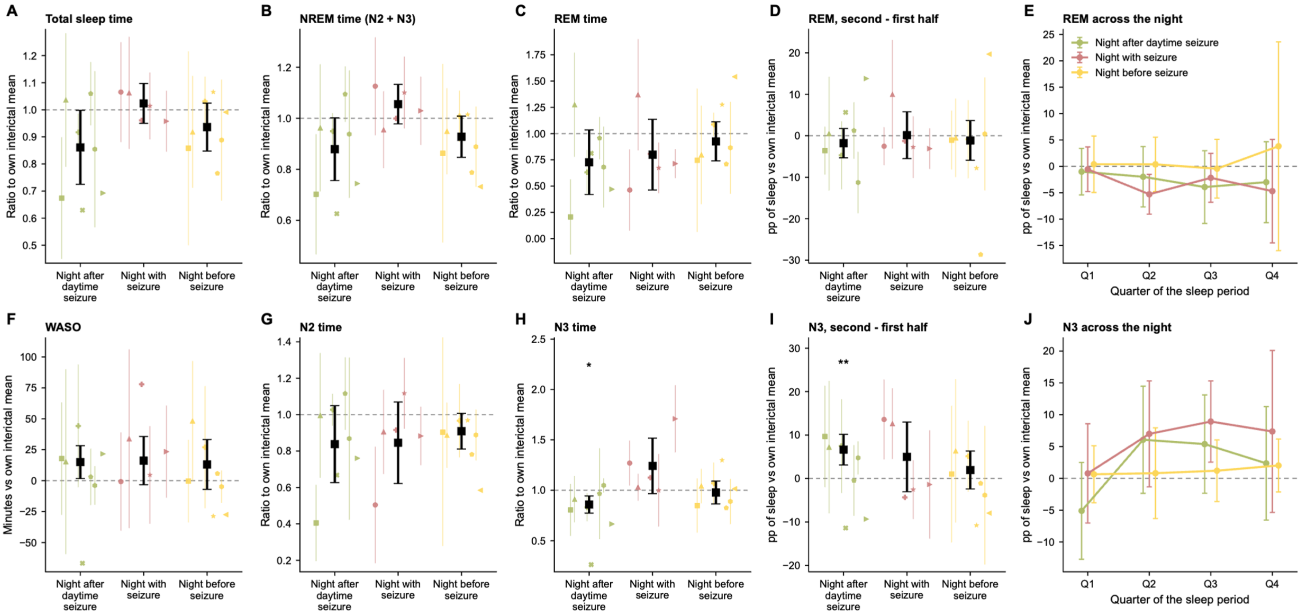



Nights after a daytime seizure (green, 44 nights, 7 patients), nights with a seizure during the sleep period (pink, 31 nights, 5 patients) and nights before a seizure (yellow, 32 nights, 7 patients), as defined in Figure 1D, are each shown relative to the same patient's interictal mean (dashed line). (A–C, G, H) Total sleep time (A), NREM (N2 + N3) time (B), REM time (C), N2 time (G) and N3 time (H), as a ratio to the interictal mean. (F) WASO, as a difference in minutes. (D, I) Change in the proportion of REM (D) and N3 (I) sleep from the first to the second half of the sleep period, as a difference in percentage points. (E, J) Proportion of REM (E) and N3 (J) sleep in each quarter of the sleep period (Q1–Q4), as a difference from the interictal mean in percentage points. Points show estimates with 95% CIs. In A–D and F–I, symbols show patient means and bars show the SD across nights. Black squares show model estimates with 95% CIs. Comparisons used night-level linear mixed-effects models with a random intercept and a random slope for night category per patient. Ratios were tested on a logarithmic scale. P values were corrected with the Benjamini–Hochberg procedure across the 24 tests in A–D and F–I (eight measures × three categories). The 24 quarter-wise tests in E and J were corrected separately and are descriptive. *$q < .05$, **$q < .01$.

### Figure S15. FBTCS history analysis excluding the patient with uncertain seizure type

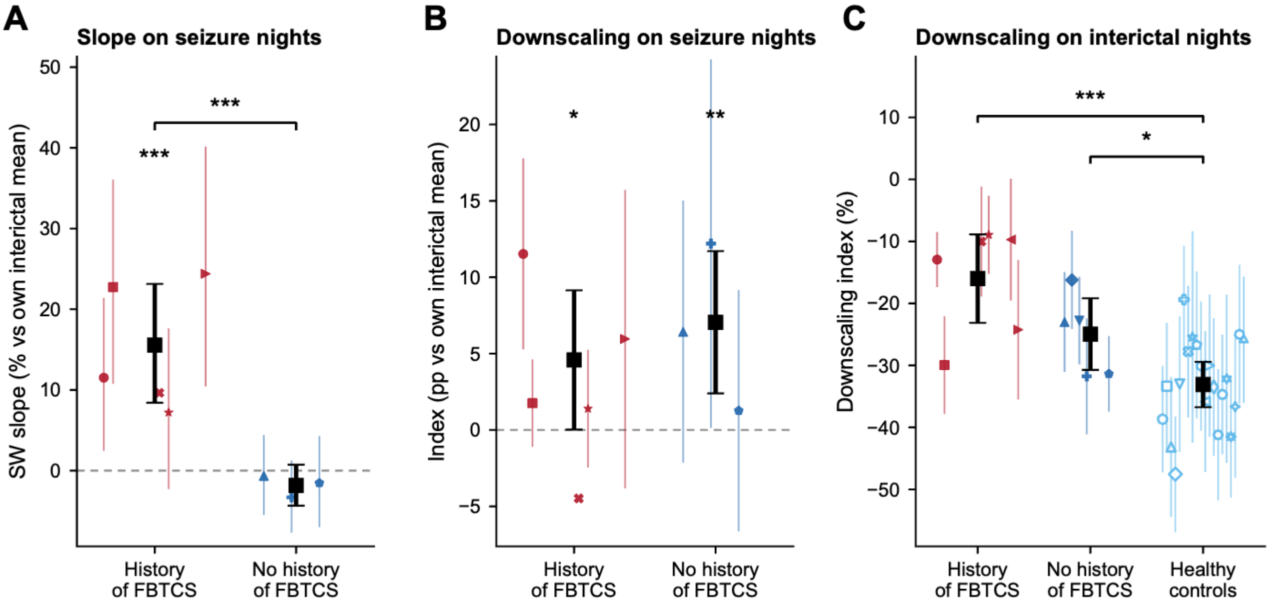


Same analyses as Figure 5 after excluding the patient whose seizure type was uncertain (hollow symbol in Figure 5). Six patients had a history of FBTCS and five did not. Symbols show each patient's mean across nights, and bars show the SD across those nights. The patient with a single seizure-associated night has no bar. Black squares show model estimates with 95% CIs. (A, B) Change on seizure-associated nights relative to the patient's own interictal mean (dashed line) in whole-night mean SW slope (A) and slope downscaling index (B). The FBTCS-history group contributed 5 patients and 41 nights, and the group without a history of FBTCS contributed 3 patients and 35 nights. (C) Downscaling index on interictal nights, with healthy controls (hollow light-blue symbols, 20 participants) as a separate column. Estimates and symbols are shown at the mean age of 38 years. Models as in Figure 5. Asterisks mark uncorrected p values (*$p < .05$, **$p < .01$, ***$p < .001$).

### Figure S16. FBTCS history analysis restricted to seizures during the sleep period

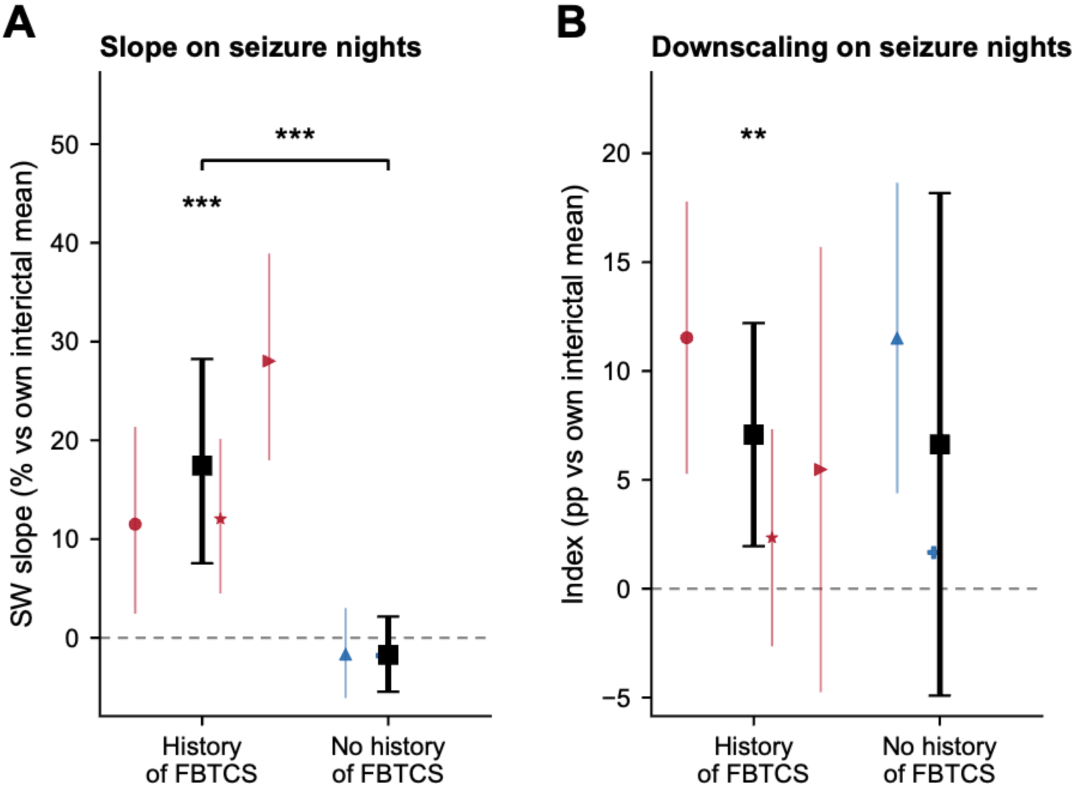


Same analyses as Figure 5A and B, with seizure-associated nights restricted to nights whose seizures all occurred during the sleep period (nights with a seizure, as in Figure 4). Nights after a daytime seizure and nights with seizures both before and during the sleep period were excluded. The FBTCS-history group contributed 3 patients and 24 nights, and the group without a history of FBTCS contributed 2 patients and 7 nights. The patient with a single such night has no bar. (A) Whole-night mean SW slope and (B) slope downscaling index, relative to the patient's own interictal mean (dashed line). Symbols, estimates and models as in Figure 5. Asterisks mark uncorrected p values (**$p < .01$, ***$p$

### Figure S17. Seizure duration and the slow-wave response by FBTCS history

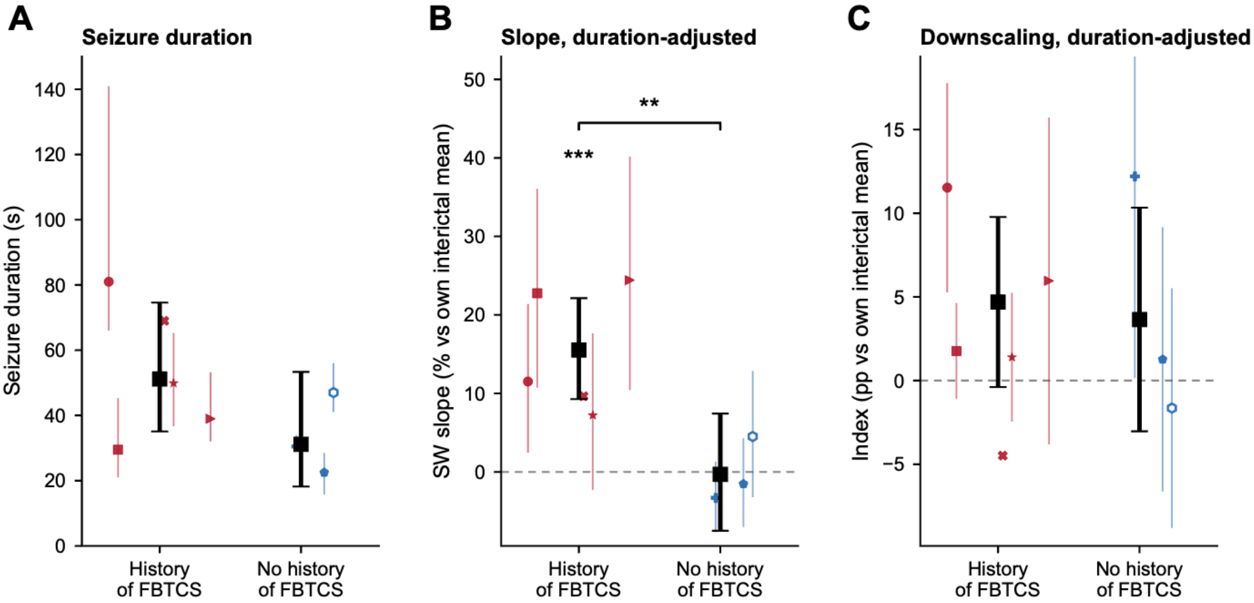



(A) Duration of the seizures on seizure-associated nights (a seizure in the 8 h before sleep onset or during the sleep period) in patients with (red) and without (blue) a history of FBTCS. Symbols show each patient's median duration and bars the interquartile range of their seizures. Black squares show group geometric means with 95% CIs from a linear mixed-effects model of log-transformed duration with a random intercept per patient (75 seizures, 8 patients). Durations were not available for one patient without a history of FBTCS. The hollow symbol marks the patient whose seizure type was uncertain. (B, C) Change in whole-night mean SW slope (B) and slope downscaling index (C) on seizure-associated nights relative to the patient's own interictal mean (dashed line), as in Figure 5A and B, with the night's total seizure duration (log-transformed) as a covariate. Only seizure-associated nights on which every seizure had a known duration were included (41 nights from 5 patients with and 15 nights from 3 patients without a history of FBTCS). Symbols show each patient's mean change and bars the SD across nights. Black squares show the model estimates for a night with seizures of average duration, with 95% CIs. Asterisks above a column compare seizure-associated with interictal nights, and brackets compare the two groups. Asterisks mark uncorrected p values (**$p < .01$, ***$p < .001$).
